# Polygenic burden in transcriptional regulators contributes to schizophrenia risk and clinical heterogeneity

**DOI:** 10.64898/2026.12.02.26369495

**Authors:** Gemma Riquelme-Alacid, Daniel Herrera-Escartín, Carmen Almodóvar-Payá, Maria Guardiola-Ripoll, Noemí Hostalet, Mariona Latorre-Guardia, Amalia Guerrero-Pedraza, Josep Salavert, Llanos Torres, Antonio Arévalo, Raymond Salvador, Salvador Sarró, Mercè Madre, Edith Pomarol-Clotet, Belén Ramos, Mar Fatjó-Vilas

## Abstract

Transcriptional regulation, involving transcription factors (TF) and modulators (TM), plays a central role in controlling the expression of multiple genes and may link schizophrenia (SZ) genetic risk to disease-relevant biological pathways. However, its contribution to SZ susceptibility and clinical heterogeneity across development remains poorly understood. We examined whether common variation within TF and TM gene sets captures SZ-associated signal and whether this contribution varies with expression across neurodevelopmental stages.

We stratified TF and functionally prioritized TM into global, prenatal, and postnatal panels using BrainSpan expression data. We performed competitive gene-set analyses using SZ GWAS summary statistics. We evaluated six panel-specific polygenic scores (PGS) in 310 participants (183 with SZ; 127 controls) and tested associations with symptoms’ severity in patients (PANSS). BioGRID permutation analyses assessed physical connectivity between proteins encoded by symptom-related genes.

Both TF and TM were significantly enriched for SZ-associated genetic signal. Global and prenatal TF and TM PGSs were associated with SZ, but postnatal PGSs were not. Within patients, symptom-related effects were restricted to TM, with global and prenatal PGSs associated with greater severity across all PANSS dimensions and postnatal PGS with the positive dimension. The postnatal TM panel showed excess connectivity with positive symptom-associated genes, whereas prenatal TM showed no enrichment.

These findings support a developmentally structured contribution of transcriptional regulation to SZ genetic risk and clinical heterogeneity, with TM showing a specific relationship with symptom severity. This framework could guide mechanistic and biomarker studies aimed at patient stratification, ultimately contributing to more personalized therapeutic approaches.

## 1. Introduction

Schizophrenia (SZ) is a severe and complex psychiatric disorder, with a prevalence around 1% and consequences for quality of life and social and occupational functioning (Kahn et al., 2015; McCutcheon et al., 2020). Clinically, it presents heterogeneously, with symptoms varying in type and severity within and between individuals (Jauhar et al., 2022; Owen et al., 2023).

This marked clinical heterogeneity stems from the disorder’s multifactorial etiology and has driven extensive research into the biological mechanisms underlying SZ, with genetic factors as a major focus of investigation (Sullivan et al., 2024). Heritability estimates near 80% (Sullivan et al., 2003) and genome-wide association studies (GWAS) identifying numerous loci associated with predisposition to the disorder (Ripke et al., 2014; Trubetskoy et al., 2022) support the genetic component of SZ. These findings have validated SZ as a disorder with a polygenic architecture, in which multiple common variants of small effect jointly contribute to genetic vulnerability. In this context, polygenic scores (PGS) summarize this accumulated genetic burden into a single quantitative measure (Wray et al., 2018).

In this context, gene set analyses derived from GWAS indicate that variants associated with SZ risk converge on biological processes involved in brain development and synaptic function (Trubetskoy et al., 2022; Zhang et al., 2022). These findings align with the neurodevelopmental hypothesis of SZ (Birnbaum and Weinberger, 2024; Weinberger, 1996), which proposes that early developmental disturbances contribute to the emergence of the disorder later in life. Although prenatal and postnatal neurodevelopment unfold as a continuous and interdependent process, each period is characterized by partly distinct biological programs. Prenatal development is primarily driven by progenitor proliferation and fate specification, neurogenesis, neuronal migration, cortical patterning and initial circuit formation (Miller et al., 2014; Silbereis et al., 2016). By contrast, postnatal neurodevelopment increasingly involves neuronal and synaptic maturation, activity-dependent circuit refinement, synaptic pruning, and myelination, which extend through adolescence and early adulthood (Kang et al., 2011; Petanjek et al., 2011). Therefore, early deviations in neurodevelopmental trajectories might modify the biological substrate upon which later maturational processes act, ultimately compromising proper brain function and favoring the onset of the first clinical manifestations of SZ in early adulthood (Birnbaum and Weinberger, 2024; Fatemi and Folsom, 2009).

Within this neurodevelopmental framework, transcriptional regulation represents a critical layer linking genetic vulnerability to the molecular programs governing brain development (Griffin et al., 2022; Lelli et al., 2012; Stallcup and Poulard, 2020). The spatiotemporal precision of these programs is shaped by the coordinated action of transcription factors (TF) and transcriptional modulators (TM), whose composition and interactions change across development in parallel with marked transcriptional reorganization occurring before birth and throughout postnatal maturation (Kang et al., 2011). TF bind directly to specific DNA sequences to activate or repress the transcription of target genes, and their activity depends on the regulatory context and the availability of interacting components (Lambert et al., 2018). Complementing this sequence-specific function, TM are understood in a broad operational sense as proteins that do not necessarily bind DNA directly, but modulate TF activity through protein-protein interactions, chromatin regulation, and recruitment of the transcriptional machinery (Stallcup and Poulard, 2020). By modifying chromatin accessibility and TF-associated regulatory complexes in response to intracellular and extracellular signals, TM help determine which target genes are regulated by a given TF in a particular cellular and developmental context (Stallcup and Poulard, 2020; Talukdar and Chatterji, 2023). Consequently, the same TF may generate different transcriptional responses depending on the availability and activity of its interacting TM (Lelli et al., 2012; Weidemüller et al., 2021).

The relevance of transcriptional regulation in SZ is supported by genetic and functional studies implicating individual transcriptional regulators and regulatory networks in neuronal differentiation and cortical maturation, as well as in the capacity to respond to cellular signals during neurodevelopment (Burbach et al., 2003; Helaly and Al-Emam, 2026; Quednow et al., 2014; Trubetskoy et al., 2022). Evidence is more extensive for TF, whereas research on TM remains more fragmented and has largely focused on individual coregulators and epigenetic regulators, including components of chromatin complexes required for neural development, cell identity, and neuronal function (Singh et al., 2016; Talukdar and Chatterji, 2023). Complementary evidence comes from partitioned heritability analyses showing enrichment of SZ heritability in regulatory regions of the fetal brain (Finucane et al., 2015).

However, whether common genetic variation in genes encoding TF and TM collectively captures SZ-associated genetic signal, and whether this signal differs according to their prenatal and postnatal expression, remains insufficiently characterized. Moreover, most genetic studies have focused on diagnostic susceptibility, whereas less is known about how this polygenic variation relates to clinical heterogeneity among individuals with SZ (David et al., 2023). This question is particularly relevant in a disorder with high heterogeneity in both symptom pattern and severity, where certain genetic factors may modulate the clinical profile without necessarily contributing to diagnostic risk (Edwards et al., 2016; Ruderfer et al., 2018).

Overall, this study aimed to determine whether genes involved in transcriptional regulation, distinguishing between TF and TM, concentrate SZ-associated genetic signal through gene-set analyses and PGS. We further explored whether this signal differs between genes with differential prenatal and postnatal expression patterns and whether the polygenic burden derived from these panels is associated with symptom dimensions in individuals with SZ (Figure 1).

**Figure 1.**
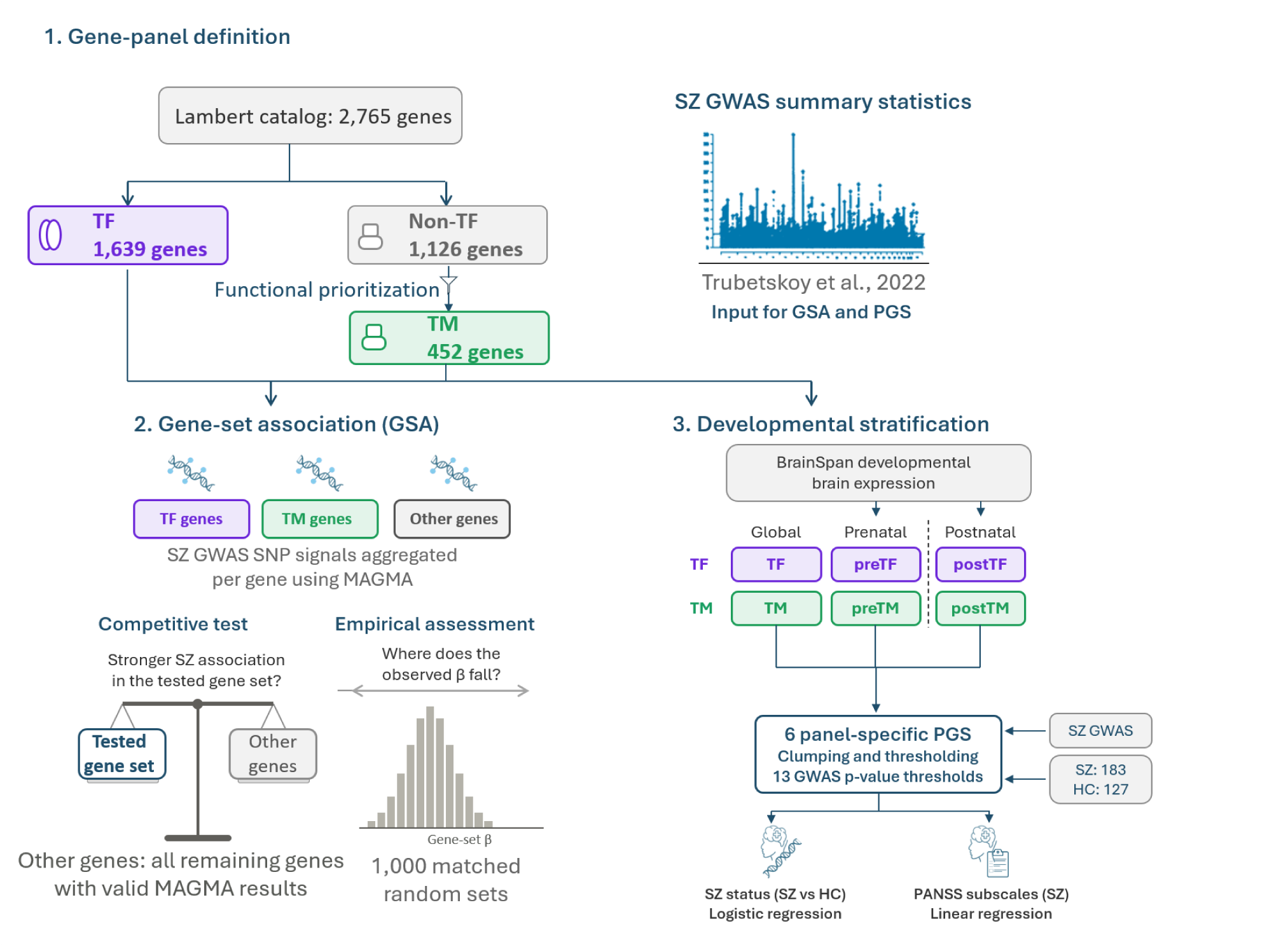
Schematic workflow of gene panel definition, gene-set association analyses, and polygenic scoring. **(1)** The Lambert et al. (2018) catalog was used to define the gene panels. The original TF classification was adopted directly, yielding 1,639 TF genes, whereas functional prioritization of non-TF genes yielded 452 TM genes. **(2)** SNP association signals from SZ-GWAS summary statistics (Trubetskoy et al., 2022) were integrated at the gene level using MAGMA. Competitive tests compared each panel against all remaining background genes with valid MAGMA results. Empirical significance was evaluated using 1,000 matched random gene sets sampled outside the tested panel, adjusting for gene set size and SNP count per gene. **(3)** Gene panels were stratified into prenatal and postnatal subpanels based on preferential differential expression across neurodevelopmental periods using BrainSpan data across all available brain regions. Six panel-specific PGS were generated across 13 GWAS p-value thresholds using clumping and thresholding. Associations between panel-specific PGS and case-control status were assessed in the analytical sample (183 SZ and 127 HC) via logistic regression, whereas associations with PANSS symptom dimensions were analyzed within the SZ group via linear regression. Scales and distribution plots are schematic. *Abbreviations:* SZ, schizophrenia; HC, healthy controls; TF, transcription factors; TM, transcriptional modulators; GWAS, genome-wide association study; SNP, single-nucleotide polymorphism; GSA, gene-set association; PGS, polygenic scores; PANSS, Positive and Negative Syndrome Scale.

## 2. Experimental procedures

### 2.1 Participants and clinical assessment

The study sample has been described previously (Riquelme-Alacid et al., 2026). Briefly, 352 participants were initially recruited. Patients were recruited from inpatient and outpatient units of Fundació Hospitalàries in the province of Barcelona (Spain), and healthy controls (HC) were recruited from the same catchment area. All participants were of European ancestry and were aged between 18 and 65 years. Exclusion criteria included major medical illness, neurological disorders, conditions affecting cognitive or brain function, history of head trauma with loss of consciousness, and current or past substance abuse or dependence. For HC, additional exclusion criteria included a personal or family history of psychiatric treatment or contact with psychiatric services.

SZ diagnosis was established according to DSM-IV-TR criteria through structured interviews conducted by two psychiatrists. Clinical symptoms were assessed using the Positive and Negative Syndrome Scale (PANSS). Four PANSS scores were derived: positive, negative, general psychopathology and total PANSS.

### 2.2 Genomic DNA extraction, genotyping, quality control, and imputation

Genomic DNA extraction, genotyping, quality control, phasing, and genotype imputation followed the procedures described in a previous study from our group (Riquelme-Alacid et al., 2026). According to these procedures, data from 42 individuals were excluded, resulting in a final sample of 310 participants for genetic analyses: 183 individuals with SZ (59.0%) and 127 HC (41.0%). After imputation, approximately 7.6 million variants were retained for downstream analyses. Supplementary Methods 1.1 provides detailed information on genotyping procedures, quality control criteria, and imputation parameters.

### 2.3 Definition of transcription factor and transcriptional modulator gene sets

The human transcription factor catalog compiled by Lambert et al. (2018) was used as the framework to define the TF and TM gene sets. The full Lambert catalog includes 2,765 genes, with 1,639 TF and 1,126 non-TF transcription-related genes (non-TF). The complete list of 1,639 genes classified as TF by Lambert et al. (2018) was adopted as the predefined TF set without further reclassification. The non-TF underwent evidence-based prioritization to identify transcriptional modulators (Supplementary Figure S1A). An overview of the gene panels, their initial sizes, and their representation in the different analyses is provided in Supplementary Table S1.

The TM category was designed to capture non-TF proteins involved in transcriptional co-regulation, chromatin regulation, or transcription-related regulatory complexes. The 1,126 Lambert non-TF genes were evaluated using evidence from Gene Ontology (GO; (Carbon et al., 2017)), Reactome (Milacic et al., 2024), animal transcription factor database (AnimalTFDB, (Shen et al., 2023)) and transcription co-factors database (TcoFBase, (Zhang et al., 2022)). Evidence from these sources was integrated using a cumulative weighted score, assigning 1 point per source of direct evidence for a transcriptional modulatory role and 0.5 points per source of broader evidence. Genes with a total score ≥ 2 were retained as TM, resulting in a final set of 452 genes for subsequent analyses. Full details of the evidence sources and scoring system are provided in Supplementary Methods 1.2, Supplementary Table S2 and Supplementary Figure S1B.

### 2.4 Gene-set association analysis of transcription-related panels

To assess whether transcription-related gene panels were enriched for SZ association signals, we performed competitive gene-set analyses using MAGMA v1.10 (de Leeuw et al., 2015) using summary statistics from the SZ GWAS by Trubetskoy et al. (2022). SNP-level association signals were aggregated into gene-level association statistics. Competitive models tested whether genes within each TF or TM panel showed a stronger association with SZ than the remaining genes included in the analysis. As an additional empirical assessment, results were compared with those obtained for 1,000 matched random gene sets sampled from the same analyzed gene universe, excluding genes belonging to the tested panel. Sampling and matching procedures are described in Supplementary Methods 1.3. Supplementary Tables S3 and S4 provide the autosomal TF and TM gene lists used in these analyses, including their GRCh37 coordinates.

### 2.5 Stratification of transcription factor and transcriptional modulator gene sets according to developmental brain expression

To explore whether the genetic burden captured by transcription-related gene panels differed according to developmental timing, the TF and TM sets were stratified using whole-brain transcriptomic data from the Atlas of the Developing Human Brain (BrainSpan) (Kang et al., 2011; Sunkin et al., 2013). Using the BrainSpan differential expression tool, prenatal stages were defined as 8-38 post-conception weeks and postnatal stages as birth to 40 years. The resulting prenatal and postnatal gene lists were filtered using a differential expression threshold of p < 5×10^-8^.

Each development gene list was then intersected separately with the TF or TM sets, generating four panels: prenatal TF (preTF; n = 828), postnatal TF (postTF; n = 249), prenatal TM (preTM; n = 271) and postnatal TM (postTM; n = 85). Full details of the stratification procedure are provided in Supplementary Methods 1.4 and Supplementary Tables S5a-S5d.

### 2.6 Polygenic score calculation

Six panel-specific PGS were calculated: TF, preTF, postTF, TM, preTM, and postTM, using the summary statistics from the SZ GWAS by Trubetskoy et al. (2022). PGS calculation followed the same clumping and thresholding strategy described previously (Riquelme-Alacid et al., 2026). Briefly, for each gene panel, PGS were generated across 13 GWAS p-value thresholds, ranging from 5 x 10^-8^ to 1.0. Threshold-specific PGS were first screened using unadjusted binary logistic regression models for SZ status, and threshold performance was evaluated according to the lowest nominal p-value and Nagelkerke’s pseudo-R^2^ (Supplementary Figure S2). Selected PGS were subsequently tested in covariate-adjusted models. Given the available sample size, threshold selection and subsequent covariate-adjusted analyses were performed in the full analytical sample, without an independent tuning or validation subset.

For the TM panel, two candidate thresholds identified during the initial screening, p < 0.05 (TM005) and p < 5 x 10^-3^ (TM5e-3), were retained for additional evaluation. GO and Reactome enrichment analyses were used to characterize the genes represented at each threshold, and term-wise comparisons assessed whether the additional genes captured by TM005 differed functionally from those retained at TM5e-3. The final TM threshold was selected considering total adjusted model fit, gene coverage, and the functional annotation results. Supplementary Methods 1.5 provide full methodological details.

### 2.7 Statistical analysis

Statistical analyses were performed using SPSS (version 24.0; IBM Corp., Armonk, NY, USA), R version 4.5.0 and RStudio (R Studio Team, 2021; RStudio, 2011)). Visualizations were generated with the ggplot2 library (Wickham et al., 2016).

Sociodemographic and clinical variables were described as mean and standard deviation for continuous variables, and as frequencies and percentages for categorical variables. Group comparisons were performed using Student’s t-test and the chi-square test, respectively.

The association between selected polygenic scores and SZ diagnosis was assessed using binary logistic regression models for each PGS. Models were built hierarchically in two blocks. Block 1 included age, sex, and the first four genetic ancestry principal components. Block 2 added the PGS under analysis. Results were reported as odds ratios, 95% confidence intervals, Wald statistics, p-values, and Nagelkerke’s pseudo-R^2^ for each model block.

To assess whether PGS-TF and PGS-TM contributed non-redundant information to SZ diagnosis, PGS-TM was added to a model including covariates and PGS-TF, and vice versa. The incremental contribution of the second PGS was assessed using likelihood ratio test and changes in Nagelkerke’s pseudo-R^2^. An additional model included covariates, both PGS and their interaction term (PGS-TF x PGS-TM) to assess whether the association of either score with SZ diagnosis depends on the level of the other.

The association between selected PGS and clinical variables was assessed within the SZ group using separate multiple linear regression models for each PGS-outcome combination. Models were also built hierarchically in two blocks. Block 1 included age, sex, the first four genetic ancestry principal components, chlorpromazine equivalent dose, and illness duration. Block 2 added the PGS under analysis. Results were reported as unstandardized beta coefficients, standard errors, 95% confidence intervals, standardized beta coefficients, p-values, adjusted R^2^, and the change in R^2^ associated with PGS inclusion.

As a complementary exploratory analysis, we used human physical-interaction data from BioGRID (Stark et al., 2006) to assess connectivity between proteins encoded by genes in the global, prenatal, and postnatal TM panels and those encoded by genes associated with positive or negative symptom dimensions in SZ. This analysis explored protein-level connection between TM and symptom-associated genes. As no standardized symptom-specific gene sets were available, a targeted literature search was conducted, identifying a meta-analysis (Edwards et al., 2016) and a literature review (Xavier and Vorderstrasse, 2017) as suitable sources. We included gene-based associations meeting q < 0.05 from Edwards et al. (2016) and human genetic associations assigned to the corresponding symptom domain by Xavier and Vorderstrasse (2017), after harmonizing reported symbols to current HGNC nomenclature. Connectivity of the complete TM panel was evaluated against degree-matched non-TM BioGRID gene sets, whereas preTM and postTM panels were compared with random subsets of equivalent size drawn from the complete TM panel. Empirical one-sided p-values were estimated from 10,000 permutations and corrected across all comparisons using the Benjamini–Hochberg procedure. Full details of the literature search, gene curation, and connectivity analyses are provided in Supplementary Methods 6 and Supplementary Table S6.

In all analyses, when multiple associations were tested, p-values were corrected using the Benjamini–Hochberg procedure to control the false discovery rate. Results with FDR < 0.05 were considered statistically significant.

## 3. Results

### 3.1 Sociodemographic and clinical characteristics of participants

The sociodemographic and clinical characteristics of the sample are summarized by diagnostic group in Table 1. Significant between-group differences were observed for age and sex distribution; accordingly, both variables were included as covariates in subsequent association models. Clinical variables specific to the SZ group include chlorpromazine equivalent dose (CPZ), illness duration and PANSS scores.

**Table 1.** Sociodemographic and clinical variables.

| **Sociodemographic and clinical variables** |  |  |  |
| **Variables** | **HC** | **SZ** | **Statistics** |
|---|---|---|---|
| Age | 38.1 (11.8) | 42.9 (11.2) | T = -3.72 (p < 0.001) |
| Male / Female (n) | 65 / 62 | 132 / 51 | χ<sup>2</sup> = 14.20 (p < 0.001) |
| CPZ (equivalents mg/day) | — | 555.4 (419.9) | — |
| Illness duration (years) | — | 18.9 (11.0) | — |
| PANSS total | — | 68.1 (18.2) | — |
| PANSS negative | — | 20.3 (7.2) | — |
| PANSS positive | — | 15.6 (5.7) | — |
| PANSS GP | — | 32.2 (9.2) | — |

Descriptive data are shown for HC and SZ participants. Continuous variables are presented as mean (SD) and sex is reported as the percentage of males. CPZ equivalents, illness duration, and PANSS scores are provided for the SZ group. Age and sex were compared between groups using Student’s t-test and the chi-square test, respectively.
*Abbreviations:* HC, healthy controls; SZ, schizophrenia; CPZ, chlorpromazine; PANSS, Positive and Negative Syndrome Scale; GP, general psychopathology.

### 3.2 Competitive gene-set analysis of transcription factor and transcriptional modulator gene sets

The main competitive gene-set association analyses focused on the two predefined regulatory gene sets, comprising 1,508 TF and 412 TM after GSA-specific filtering (Supplementary methods 1.3 and Supplementary Table S1). Both gene sets showed significant associations with SZ. The TF set was associated with SZ in the competitive GSA model (β = 0.082, SE = 0.034, p = 0.007), with additional support from the empirical analysis based on matched random gene sets (emp-p = 0.001). Similarly, the TM set showed a significant association with SZ (β = 0.109, SE = 0.057, p = 0.029; emp-p = 0.001) (Supplementary Figure S3).

To assess whether the SZ association observed for the TM panel extended to the broader Lambert non-TF set from which it was derived, we conducted a complementary competitive gene-set analysis. This broader set, comprising 1,000 genes after filtering, did not reach statistical significance (β = 0.052, SE = 0.037, p = 0.080). We also evaluated the full Lambert catalog (encompassing both TF and non-TF), and the combined TF and TM set. Both were significantly associated with SZ: the full Lambert catalog including 2,508 genes after filtering (β = 0.073, SE = 0.026, p = 0.002; emp-p = 0.001), and the combined TF and TM set included 1,920 genes (β = 0.090, SE = 0.046, p = 0.005; emp-p = 0.001) (Supplementary Figure S4). These results indicate that restricting the broad non-TF category to functionally prioritized TM identified a significant SZ-associated signal that was not detected in the broader non-TF set. Moreover, combining TF with TM captured a significant signal while providing a more functionally focused representation of transcription-related genes than the full Lambert catalog.

### 3.3 Association between transcription-related polygenic scores and schizophrenia status

The evaluated PGS thresholds and the numbers of SNPs and represented genes for each score are summarized in Supplementary Table S1. Several transcription-related PGS were significantly associated with SZ status (Table 2). TF and TM PGS derived from the global and prenatal regulatory panels were associated with SZ and remained significant after FDR correction. In contrast, postTM was not associated with SZ, and the association observed for postTF PGS did not survive FDR correction.

**Table 2.** Binary logistic regression for each case-control model based on PGS.

| Block1 | Baseline variables | EXP(β) | EXP(β)<br>95% CI | Wald | p-value | FDR<sub>pval</sub> | Nagelkerke pseudo-R<sup>2</sup> |
|---|---|---|---|---|---|---|---|
| 1 | Sex<br>Age<br>Ancestries | Ns | ns | ns | ns | ns | 0.07 |
| Block2 | Additional PGS variables | OR<br>(EXP(β)) | 95% CI | Wald | p-value | FDR<sub>pval</sub> | Nagelkerke’s pseudo-R2 |
| 2A | TF | 1.49 | [1.20 - 1.84] | 13.26 | 2.7 x 10<sup>-4</sup> | **1.9 x 10<sup>-4</sup>** | 0.14 |
| 2B | TM005 | 2.08 | [1.28 - 3.37] | 8.85 | 0.003 | **0.005** | 0.12 |
|  | TM5e3 | 3.37 | [1.44 - 7.91] | 7.81 | 0.005 | **0.007** | 0.11 |
| 2C | preTF | 1.55 | [1.17 - 2.05] | 9.28 | 0.002 | **0.004** | 0.12 |
| 2D | postTF | 1.52 | [1.01 - 2.29] | 3.96 | 0.047 | 0.055 | 0.09 |
| 2E | preTM | 5.41 | [1.92 - 15.2] | 10.22 | 0.001 | **0.003** | 0.12 |
| 2F | postTM | Ns | ns | ns | 0.135 | 0.135 | 0.08 |

Six BLR models were fitted to evaluate the association between SZ status and PGS derived from transcription-related gene panels. Diagnostic status was coded as HC = 0 and SZ = 1. In all models, age, sex, and the first four ancestry principal components were entered in Block1, and the corresponding PGS was added in Block2. Nagelkerke’s pseudo-R<sup>2</sup> is shown for the covariate-only model and for the full model after PGS inclusion. For each PGS, odds ratio (OR), 95% confidence interval (CI), Wald statistic, nominal p-values, the false discovery rate (FDR)-adjusted p-values and Nagelkerke’s pseudo-R<sup>2</sup> are reported.
*Abbreviations*: BLR, binary logistic regression; PGS, polygenic risk score; EXP(B), exponential of beta; CI, confidence interval; FDR<sub>pval</sub>, false discovery rate-adjusted p-value calculated using the Benjamini-Hochberg method; TF, canonical transcription factors; TM, high-confidence transcriptional modulators; pre, prenatal; post, postnatal.

For the TM panel, two PGS thresholds showed significant associations with SZ: TM005 and TM5e-3. TM005 retained 1,851 SNPs distributed across 338 genes, whereas TM5e-3 retained 459 SNPs across 186 genes. Although TM5e-3 showed greater model fit during the initial unadjusted screening (Supplementary Figure S2B), the total Nagelkerke pseudo-R^2^ of the covariate-adjusted model was slightly higher for TM005 than for TM5e-3 (0.12 and 0.11, respectively).

Independent GO and Reactome enrichment analyses identified shared enrichment across both TM thresholds in processes and pathways including transcription initiation, chromatin organization, DNA repair regulation, SUMOylation and NOTCH1 signaling (Supplementary Tables S7a-S7b). Direct comparisons identified no GO or Reactome categories that differed significantly between the additional genes captured by TM005 and those retained in TM5e-3 after FDR correction (Supplementary Table S7c). Thus, given its broader gene coverage, slightly higher adjusted model fit, and the absence of evidence of marked functional divergence, TM005 was selected as the main TM threshold for subsequent analyses.

Nested model comparisons were performed to determine whether PGS-TF and PGS-TM improved model fit beyond the other. In both directions, adding one score to a model already containing the other significantly improved model fit. By contrast, adding PGS-TF x PGS-TM interaction did not significantly improve model fit (Supplementary Table S8).

### 3.4 Association between transcription-related PGS and PANSS symptom scores

For the association analyses between PGS and PANSS symptom scores within the SZ group, the global and prenatal TM-PGS were significantly associated with all PANSS subscales, whereas postTM-PGS was associated exclusively with the positive subscale (Table 3). In contrast, no significant associations were observed between TF-derived PGS and PANSS symptom scores, either for the global, prenatal or postnatal TF panels (Supplementary Table S9).

**Table 3.** Association between TM-derived polygenic risk score and PANSS symptom scores.

| PGS | Clinical variables | Model summary |  | Coefficients of the variable of interest (PGS) |  |  |  |  |
|  |  | adj. R<sup>2</sup> | ΔR<sup>2</sup> | B (SE) | Std. β | 95% CI | p-value | FDR<sub>pval</sub> |
|---|---|---|---|---|---|---|---|---|
| TM | PANSS_P | 0.092 | 0.044 | 2.5 (1.0) | 0.218 | (0.56 - 4.53) | 0.012 | **0.037** |
|  | PANSS_N | 0.137 | 0.095 | 4.7 (1.2) | 0.320 | (2.26 - 7.11) | 2.1x10<sup>-4</sup> | **0.002** |
|  | PANSS_GP | 0.086 | 0.042 | 3.9 (1.6) | 0.212 | (0.77 - 7.17) | 0.015 | **0.037** |
| Prenatal TM | PANSS_P | 0.083 | 0.036 | 4.3 (1.9) | 0.192 | (0.56 - 8.02) | 0.025 | **0.037** |
|  | PANSS_N | 0.070 | 0.032 | 5.1 (2.4) | 0.182 | (0.39 - 9.82) | 0.034 | **0.044** |
|  | PANSS_GP | 0.085 | 0.040 | 7.3 (3.0) | 0.203 | (1.31 - 13.27) | 0.017 | **0.037** |
| Postnatal TM | PANSS_P | 0.084 | 0.036 | 16.8 (7.3) | 0.191 | (2.24 - 31.27) | 0.024 | **0.037** |
|  | PANSS_N | Ns | ns | ns | ns | ns | 0.111 | 0.111 |
|  | PANSS_GP | Ns | ns | ns | ns | ns | 0.087 | 0.098 |

For each model: age, sex, the first four ancestry principal components, chlorpromazine equivalent dose and illness duration were included as covariates. The table reports the adjusted R<sup>2</sup> of the full model, ΔR<sup>2</sup> after inclusion of the PGS term, B(SE), standardized β, 95% CI, nominal p-value and FDR-adjusted p-value.
*Abbreviations*: PGS, polygenic score; TM, high-evidence transcriptional modulators; PANSS, Positive and Negative syndrome scale; \_P, positive subscale; \_N, negative subscale; \_GP, general psychopathology subscale; adj. R<sup>2</sup>, adjusted coefficient of determination of the full model; ΔR<sup>2</sup>, change in R<sup>2</sup> from Block 1 to Block 2 after inclusion of the PGS term; B(SE), unstandardized regression coefficient with standard error; Std. β, standardized beta coefficient; CI, confidence interval; FDR<sub>pval</sub>, false discovery rate-adjusted p-value calculated using the Benjamini-Hochberg method; ns, not significant.

Finally, to explore whether the clinical associations observed for TM were supported by molecular connectivity patterns, we assessed BioGRID physical interactions between TM and symptom-related genes derived from previous studies. In permutation analyses, after FDR correction, positive symptom-related genes showed higher-than-expected connectivity with the full TM panel after degree matching, whereas negative symptom-related genes did not. When TM was stratified by developmental expression, only postTM showed higher-than-expected connectivity with positive symptom-related genes compared with random TM subsets of equivalent size, while preTM did not exceed the expected connectivity. (Supplementary Table S10 and Supplementary Figure S5).

## 4. Discussion

The present study provides evidence that transcriptional regulation contributes to the polygenic architecture of SZ, with both TF and TM gene sets capturing SZ-associated common genetic variation. This contribution was particularly consistent among genes with preferential prenatal expression, highlighting early neurodevelopment as a key context in which transcriptional regulatory mechanisms may shape SZ proneness. Notably, associations with clinical symptom dimensions were restricted to TM, suggesting that these regulatory proteins may play a distinct role in linking genetic liability to the clinical heterogeneity of SZ (Figure 2).

**Figure 2.**
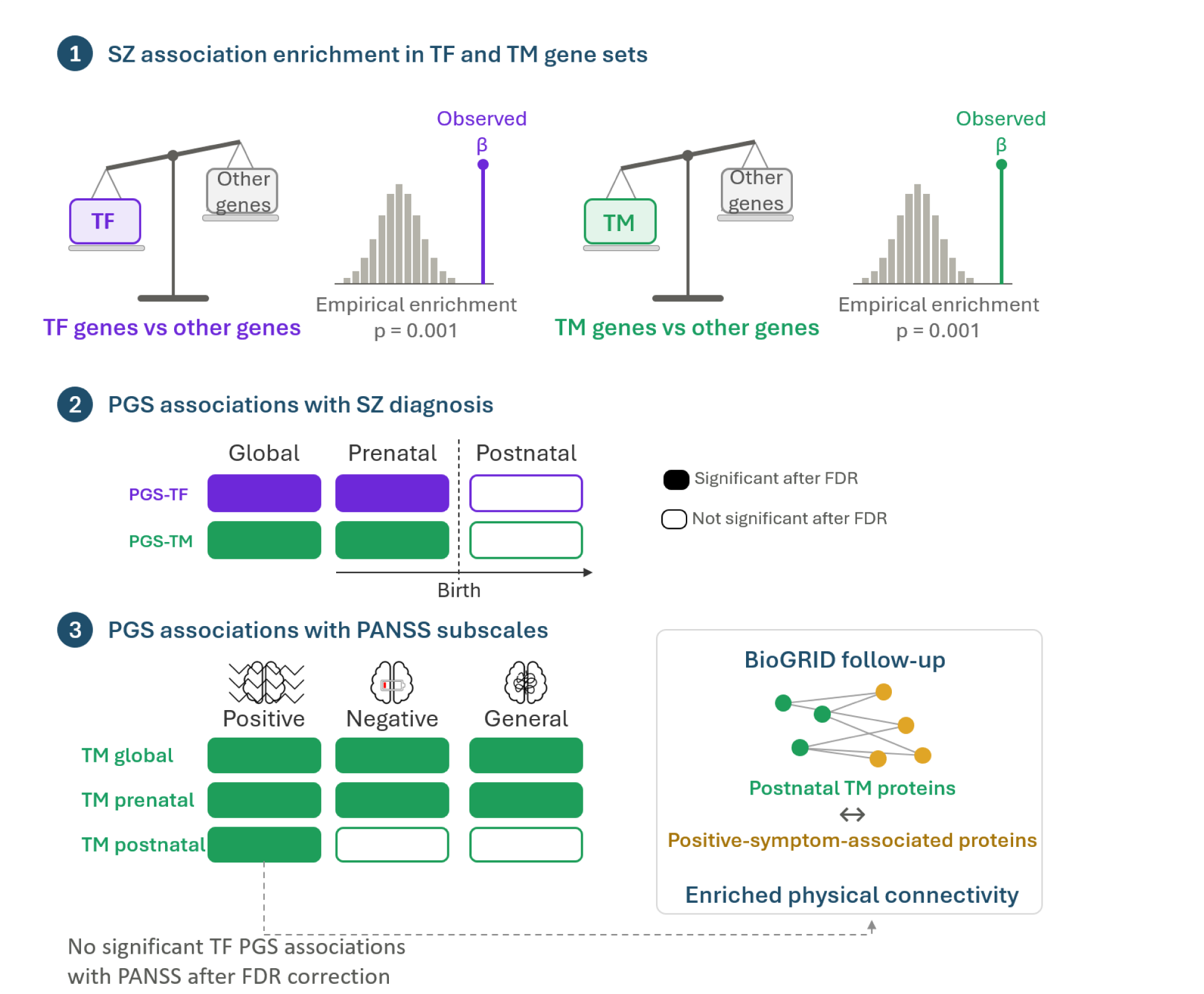
Schematic summary of the main findings across competitive gene-set enrichment, PGS and symptom dimensions. **(1)** Competitive GSA showed significant enrichment of SZ association signals in both TF and TM gene panels relative to the remaining genes analyzed by MAGMA. Comparisons with 1,000 random gene sets matched for gene-set and SNP count per gene supported both associations (empirical p = 0.001 for each panel). Histograms schematically illustrate the observed coefficients (β) relative to the empirical null distributions. **(2)** Panel-specific PGS analyses revealed significant associations with case-control status for both global and prenatally expressed TF and TM sets after FDR correction (filled boxes), whereas postnatally expressed panels showed no significant association (open boxes). **(3)** Associations between PGS and clinical symptom dimensions were restricted to the TM panels, with no TF-PGS surviving FDR correction. Global and prenatal TM-PGS were associated with positive, negative and general psychopathology PANSS scales, whereas postnatal TM-PGS was selectively associated with positive symptoms. Downstream protein-protein interaction analysis (BioGRID) revealed enriched physical connectivity between proteins encoded by the postnatal TM panel and proteins previously associated with positive symptom profiles. *Abbreviations:* SZ, schizophrenia; HC, healthy controls; TF, transcription factors; TM, transcriptional modulators; GWAS, genome-wide association study; SNP, single-nucleotide polymorphism; GSA, gene-set association; PGS, polygenic scores; PANSS, Positive and Negative Syndrome Scale; FDR, false discovery rate.

To the best of our knowledge, this is the first study specifically addressing PGS of TF and TM genes in SZ. The convergence between the enrichment observed in the competitive GSA and the higher PGS in patients than in controls supports the involvement of both TF and TM gene sets in genetic susceptibility to SZ. In addition, each PGS improved model fit after accounting for the other, suggesting that both regulatory layers captured partially non-redundant genetic information in our sample. Although we found no evidence that the association of either PGS depended on the level of the other, this does not exclude functional interactions between the proteins encoded by these gene sets.

These findings are consistent with genetic evidence linking transcriptional regulation to SZ. Several studies have identified common variants associated with the disorder in genes encoding TF, such as *TCF4*, *SP4* and *ZNF804A* (O’Donovan et al., 2008; Steinberg et al., 2011; Trubetskoy et al., 2022), which regulate gene networks involved in neuronal differentiation, neurodevelopment, and synaptic organization (Forrest et al., 2018; Ramos et al., 2007; Zhou et al., 2018). Likewise, different lines of evidence have implicated TM involved in chromatin remodeling and histone acetylation, including *SMARCA2, EP300, and CREBBP* (Koga et al., 2009; Ohayon et al., 2020; Trubetskoy et al., 2022; Whitton et al., 2016). Our findings extend this evidence from individual regulators to functionally defined gene sets, supporting an aggregate contribution of both TF and TM genes to SZ susceptibility.

Beyond transcriptional coregulation and chromatin architecture, the TM panel also included genes involved in NF-κB and NOTCH1 signaling, SUMOylation, and regulation of protein ubiquitination. These pathways overlap with molecular alterations previously reported in SZ, including perturbed NF-κB signaling (Roussos et al., 2013), Notch pathway dysregulation (Hoseth et al., 2018), and abnormalities in ubiquitin and ubiquitin-like machinery (Rubio et al., 2013). Given that TF and TM cooperate in regulating numerous downstream targets (Lelli et al., 2012; Stallcup and Poulard, 2020), the accumulation of small-effect variants across these genes could contribute to subtle deviations in transcriptional regulation that propagate through regulatory networks and affect biological programs involved in the pathophysiology of SZ.

This aggregate perspective complements functional genomics studies investigating noncoding regulatory variation affecting TF binding, chromatin accessibility, or target gene expression, including effects that depend on cellular context (Bryois et al., 2018; Gerstner et al., 2026; Huo et al., 2019). Whereas these approaches primarily capture variation in DNA regulatory elements, our results add an aggregate perspective, showing that common variation within the regulatory genes themselves is also part of the polygenic signal associated with susceptibility to SZ. In line with this, a recent study reported that the genes targeted by common risk variants were predominantly enriched for processes related to transcriptional regulation, suggesting that this mechanism may play a relevant role in genetic susceptibility to psychiatric disorders (Grotzinger et al., 2026). Notably, this enrichment was identified in the genetic signal shared across 14 psychiatric disorders, suggesting that transcriptional regulation may represent a convergent biological mechanism underlying susceptibility across diagnostic boundaries, rather than a process specific to SZ.

Interestingly, stratification by temporal expression showed that the association with SZ was more evident for the prenatal panels, for both TF and TM, than for the postnatal panels. This pattern is consistent with evidence that the regulatory architecture of SZ risk varies across developmental periods, brain regions, and cellular contexts (Jaffe et al., 2018; Li et al., 2018; Pergola et al., 2023). In particular, clustering SZ-associated genes by developmental expression patterns identified prenatal and postnatal groups with distinct functional profiles, with the prenatal group enriched for chromatin organization and transcriptional regulation (van der Meer et al., 2024). Likewise, genes targeted by risk variants shared across psychiatric disorders showed higher brain expression than those linked to disorder-specific effects, particularly during fetal and early postnatal stages (Grotzinger et al., 2026). Moreover, genes associated with the genetic signal shared by SZ and bipolar disorder were enriched in maturing and migrating excitatory neurons of the fetal brain. These findings support the value of temporal stratification for interpreting SZ-associated genetic variation and provide a complementary framework for our analysis of functionally defined TF and TM panels.

During prenatal corticogenesis, transcriptional regulation is essential for establishing cellular identities and developmental programs (Kang et al., 2011). TF sequentially activate specification programs that determine the identity and fate of progenitor populations, whereas TM modulate chromatin accessibility and the recruitment of regulatory complexes, thereby facilitating or restricting TF binding and activity at the appropriate developmental time points (Albert and Huttner, 2018; Sokpor et al., 2017). Common variants accumulated in regulators with preferential prenatal expression could therefore influence the initial establishment of these programs through distributed effects, contributing to an early biological vulnerability that may become apparent at later stages, in line with the neurodevelopmental hypothesis of SZ (Birnbaum and Weinberger, 2024; Insel, 2010).

During postnatal stages, transcriptional regulation continues to support neuronal maturation, circuit refinement, and context-dependent adjustment of previously established neuronal programs. TF translate neuronal activity and environmental signals into transcriptional changes, whereas TM modulate chromatin and help maintain neuronal identity, thereby shaping TF activity in each context (Chen et al., 2017; Stroud et al., 2020; West and Greenberg, 2011). Thus, environmental influences can affect transcriptional programs during both prenatal and postnatal development, while the cellular processes and regulatory contexts change across these periods. From this perspective, the less consistent associations observed for the postnatal panels in the case-control analyses could reflect differences in their developmental roles, although our analyses cannot directly establish the mechanisms underlying this pattern. While acknowledging the need to further investigate the impact of gene set size and SNP coverage across panels, these findings highlight the value of examining polygenic burden not only in relation to the functional systems involved, but also in terms of their regulatory roles and developmental timing.

Such temporal developmental and functional distinctions may also help distinguish mechanisms related to susceptibility from those involved in subsequent clinical modulation. In this regard, in our sample, the relationship between regulatory polygenic burden and symptom severity was restricted to TM. The association of the prenatal TM PGS with both SZ status and all three symptom dimensions suggests that genetic burden in these regulators may contribute to both disease susceptibility and broader clinical severity, consistent with previous evidence linking genome-wide SZ polygenic risk to PANSS dimensions (Smigielski et al., 2021). In contrast, the postnatal TM PGS was particularly associated with positive symptoms despite showing no association with SZ status, suggesting a potential role for postnatal TM in modulating clinical expression rather than disease susceptibility. Given their involvement in chromatin regulation and activity-dependent transcription, variation in these regulators could influence the functional adjustment of established neural circuits. This interpretation is consistent with the concept of modifier genes, whose variation may influence clinical phenotype or severity without directly contributing to disease susceptibility (Edwards et al., 2016), although this hypothesis requires validation in specific brain regions, cell types, and developmental stages.

The network analysis further supported for the specific involvement of postnatal TM in positive symptoms. The postnatal TM panel, whose PGS was selectively associated with this clinical dimension, also showed more physical interactions than expected with proteins encoded by genes previously linked to positive symptoms, highlighting this panel as a candidate molecular substrate of positive symptom severity. Although BioGRID integrates static interactions from multiple tissues and does not permit causal or directional regulatory inference, this convergence identifies a testable molecular basis and prioritizes specific interactions for validation in brain- and cell type-specific networks.

The main strength of this study lies in its multiscale approach, which integrates population-level evidence from a competitive GSA based on a large GWAS with individual-level PGS analyses, temporal stratification using BrainSpan, and interactome topology. However, selecting and evaluating PGS thresholds in the same sample may have introduced some overfitting, whereas the sample size and the smaller number of genes in some panels, particularly postnatal TM, may have reduced statistical power. Likewise, profiles derived from bulk brain tissue do not fully capture cellular and regional specificity, and the operational definition of TM may exclude less well-characterized modulators. In addition, the static and multi-tissue nature of BioGRID makes the network analyses exploratory, whereas the cross-sectional design and predominance of patients with chronic illness limit inferences about clinical trajectories. Despite these limitations, the study provides proof of concept for characterizing the functional and temporal organization of the polygenic architecture of SZ. The observed associations should be confirmed in larger and more diverse independent cohorts, complemented by longitudinal designs or studies focused on first-episode psychosis. Moreover, given that transcriptional regulation may also contribute to the genetic signal shared across psychiatric disorders (Grotzinger et al., 2026), future studies including other diagnoses, such as bipolar disorder, could clarify whether the polygenic burden captured by these panels is specific to SZ.

Taken together, this study shifts the analysis of transcriptional regulation in SZ from isolated regulators toward a distributed architecture organized by molecular function and the temporal context of neurodevelopment. Integrating polygenic burden, clinical expression, and protein connectivity provides a systems-level view of the relationship between susceptibility and phenotypic expression. This approach may help refine our understanding of the pathophysiological basis of SZ and points to TM networks associated with positive symptoms as a starting point for investigating biomarkers of clinical severity and potential therapeutic targets, with potential long-term implications for patient stratification and more personalized therapeutic approaches.

## Data Availability

All data produced in the present study are available upon reasonable request to the authors.

## Contributors

G. Riquelme-Alacid, B. Ramos, and M. Fatjó-Vilas conceived and designed the study. G. Riquelme-Alacid, D. Herrera-Escartín, M. Guardiola-Ripoll, B. Ramos, and M. Fatjó-Vilas developed the methodology. G. Riquelme-Alacid, D. Herrera-Escartín, C. Almodóvar-Payá, M. Guardiola-Ripoll and N. Hostalet managed and curated the data. G. Riquelme-Alacid performed the analyses and prepared the visualizations. All authors conducted the investigation. E. Pomarol-Clotet, B. Ramos, and M. Fatjó-Vilas provided the study resources, and M. Madre, Ramos, and M. Fatjó-Vilas obtained funding. B. Ramos and M. Fatjó-Vilas supervised the study. G. Riquelme-Alacid and M. Fatjó-Vilas wrote the first draft of the manuscript. All authors reviewed and edited the manuscript and approved the final version.

## Ethical Statement

All participants provided written consent after being informed about the study procedures and implications. The study was approved by the Research Ethics Committees of Germanes Hospitalàries (PR-2018-28) and Institut de Recerca Sant Joan de Déu (PIC-128-18). All participants provided written informed consent about the study procedures and implications, which were carried out according to the Declaration of Helsinki.

## Availability of data and materials

The data supporting the findings of this study are available from the corresponding authors upon reasonable request.

## Acknowledgements

The authors thank all the participants; without their generosity, this study would not have been possible.

This work has been carried out as part of the Bioquímica, Biología Molecular I Biomedicina doctoral programme at the Universitat Autònoma de Barcelona.

