## Supplementary1 for "Polygenic burden in transcriptional regulators contributes to schizophrenia risk and clinical heterogeneity"

This document provides supplementary methods, figures, and selected tables supporting the analyses presented in the main manuscript. It includes extended and sensitivity analyses of transcription factor (TF) and transcriptional modulator (TM) gene panels, together with complementary exploratory analyses. Longer gene-level and functional annotation tables are provided in a separate Excel file. Figure and table numbering corresponds to citations in the main text and Supplementary Methods.

### Table of Contents



*1. Supplementary Methods*

1.1. Genomic DNA extraction, genotyping, quality control, and imputation.

1.2. Evidence-based prioritization of transcriptional modulators.

1.3. Gene-set association analysis of transcription-related panels.

1.4. Stratification of TF and TM sets according to developmental brain expression.

1.5. PGS calculation, threshold selection, and functional annotation of TM PGS thresholds.

1.5.1. PGS calculation and threshold selection.

1.5.2. Functional annotation profiling of genes represented by TM PGS thresholds.

1.6. BioGRID connectivity analysis between transcriptional modulators and symptom-related genes.

*2. Supplementary Figures (included in this document)*

2.1. Figure S1. Definition and prioritization of transcriptional regulator gene sets.

2.2. Figure S2. PRS threshold selection for transcription factor and transcriptional modulator gene sets.

2.3. Figure S3. Competitive gene-set association analysis of transcriptional regulatory gene sets in schizophrenia.

2.4. Figure S4. Sensitivity competitive gene-set association analyses in schizophrenia.

2.5. Figure S5. BioGRID physical interaction network between positive symptom-related genes and transcriptional modulators.

*3. Supplementary Tables*

3.1. Tables included in this document

Table S8. Incremental contributions and interaction between TF- and TM-based PGS in relation to SZ status.

Table S9. Association between TFs-derived polygenic risk score and PANSS symptom scores.

Table S10. BioGRID connectivity analyses between symptom-related genes and TM.

3.2. Tables provided in a separate Excel file (`Supplementary_Tables_file2.xlsx`)

Table S1. Gene-panel composition and availability for GSA and PGS analyses.

Table S2. Evidence-based prioritization of transcriptional modulators.

Table S3. Autosomal transcription factor (TF) gene panel.

Table S4. Autosomal transcriptional modulator (TM) gene panel.

Table S5a. Autosomal prenatal transcription factor (preTF) gene panel.

Table S5b. Autosomal postnatal transcription factor (postTF) gene panel.

Table S5c. Autosomal prenatal transcriptional modulator (preTM) gene panel.

Table S5d. Autosomal postnatal transcriptional modulator (postTM) gene panel.

Table S6. Genes associated with positive and negative symptoms of schizophrenia.

Table S7a. Functional enrichment profile of genes represented in the TM005 polygenic score.

Table S7b. Functional enrichment profile of genes represented in the TM5e-3 polygenic score.

Table S7c. Comparative functional profiles of the TM005-exclusive and TM5e-3 gene sets.

*4. Supplementary references*

### Supplementary Methods

#### *Supplementary Methods 1.1. Genomic DNA extraction, genotyping, quality control, and imputation*

Genomic DNA was extracted either from buccal mucosa swabs or peripheral blood samples. Buccal samples were processed using the ATP Genomic DNA Mini Tissue Kit (Teknokroma Analítica, SA, Sant Cugat del Vallès, Barcelona, Spain), whereas DNA from peripheral blood cells collected by venipuncture was isolated using the Realpure SSS Kit for DNA extraction (Durviz, SLU, Valencia, Spain).

Genome-wide genotyping was conducted with the Infinium Global Screening Array-24 v1.0 (GSA) BeadChip (Illumina, Inc., San Diego, CA, USA) at the Human Genotyping Laboratory of the Spanish National Cancer Research Centre (CeGen-ISCIII). In total, 730,059 single nucleotide polymorphisms (SNPs) were genotyped.

Genotype quality control was performed using PLINK v1.9 and PLINK v2.0 (Chang et al., 2015). Variants were removed when they showed deviation from Hardy-Weinberg equilibrium ($p < 1 \times 10^{-6}$), genotype call rate < 98%, or minor allele frequency (MAF) < 0.005. At the individual level, samples were excluded if they had missing genotype rates > 2% or showed non-European ancestry based on principal component analysis. After quality control, 447,035 SNPs and 310 individuals remained available for analysis.

Haplotype phasing was performed with Eagle v2.4. Genotype imputation was then carried out using Minimac4 through the Michigan Imputation Server, with the Haplotype Reference Consortium reference panel (HRC r1.1). All genetic positions were aligned to the GRCh37/hg19 human reference genome. After imputation, variants were retained if they had MAF > 1% and imputation quality score (Rsq) > 0.3. The final imputed dataset comprised 7,606,397 genetic variants.

#### *Supplementary Methods 1.2. Evidence-based prioritization of transcriptional modulators*

The 1,126 genes classified as non-TF transcription-related genes in the Lambert et al. catalogue (Lambert et al., 2018) were evaluated to prioritise genes with functional and annotation-based evidence supporting a role as transcriptional modulators. Because the Lambert classification was adopted as the canonical TF reference, additional databases were not used to redefine TF status. Instead, they were used exclusively to evaluate transcriptional cofactor or regulatory support among Lambert non-TF genes.

An evidence-based scoring system was implemented using four annotation resources: Gene Ontology (GO; Carbon et al., 2017), Reactome (Milacic et al., 2024), AnimalTFDB (Shen et al., 2023), and TcoFBase (Zhang et al., 2022). Gene identifier mapping and annotation retrieval were performed in R using AnnotationDbi (Huber et al., 2015) and org.Hs.eg.db. All available GO mappings were retrieved using from org.Hs.eg.db and mapped to their corresponding term names using GO.db. Reactome pathway identifiers and names were obtained using reactome.db. Data filtering, integration, and score calculation were performed using tidyverse functions, with stringr used for text-based annotation filtering when required.

GO annotations were classified into strong or broad transcription-related evidence using predefined, case-insensitive keyword searches applied to GO term names. Strong evidence was assigned when a term contained “transcription regulator activity”, “transcription coregulator activity”, “DNA-binding transcription factor”, “RNA polymerase II transcription”, “RNA polymerase II-specific”, “general transcription”, “transcription elongation”, “transcription initiation”, “mediator complex”, “coactivator”, or “corepressor”. Broad evidence was assigned using the terms “regulation of transcription”, “regulation of gene expression”, “chromatin organization”, “chromatin remodeling”, “chromatin binding”, “histone modification”, “histone acetylation”, “histone methylation”, “epigenetic”, “nucleosome”, “promoter”, or “enhancer”. When an individual GO term matched both categories, strong evidence was assigned preferentially.

Reactome pathways were classified using the same strategy. Strong transcription-related evidence was assigned when a pathway name contained “Gene expression (Transcription)”, “Generic Transcription Pathway”, “RNA Polymerase II Transcription”, “RNA Polymerase I Transcription”, “RNA Polymerase III Transcription”, “Transcriptional regulation”, or “Transcriptional regulation by”. Broad evidence was assigned using the terms “Gene expression”, “Chromatin organization”, “mRNA Splicing”, “Epigenetic regulation”,

“HDAC”, “HAT”, “histone”, “nucleosome”, “Mediator”, “SWI/SNF”, or “chromatin modifying”. Strong evidence was again prioritised when an individual pathway matched both categories.

AnimalTFDB and TcoFBase were used to identify Lambert non-TF genes annotated as transcriptional cofactors or regulators, including coactivators, corepressors, activators, and repressors. Evidence from each database contributed 1 point to the cumulative score.

Evidence collapsed into six binary categories at the gene level: strong GO evidence, broad GO evidence, strong Reactome evidence, broad Reactome evidence, AnimalTFDB cofactor annotation, and TcoFBase annotation. Each category contributed only once per gene, irrespective of the number of matching annotations or pathways. The cumulative evidence score was calculated as follows:

$$
\begin{aligned}
\textit{Evidence score} = {} & \textit{GO strong} + \textit{Reactome strong} + \textit{AnimalTFDB cofactor} + \textit{TcoFBase} + 0.5 \times \\
& \textit{GO broad} + 0.5 \times \textit{Reactome broad}
\end{aligned}
$$

where each category was coded as 1 when evidence was present and 0 otherwise. Thus, strong GO evidence, strong Reactome evidence, AnimalTFDB cofactor annotation, and TcoFBase annotation contributed 1 point each, whereas broad GO and Reactome evidence contributed 0.5 points each.

Genes were retained as TM when they reached a cumulative score $\geq 2$ and were supported by at least one strong or database-specific evidence category. Because the two broad categories could contribute a maximum of 1 point, broad transcription- or chromatin-related evidence alone was insufficient for TM classification. Likewise, a single strong evidence category without additional supporting evidence was insufficient to reach the selection threshold.

This prioritization strategy yielded a final set of 452 TM. The complete scoring criteria, matching annotations, and gene-level classification are provided in Supplementary Table S1. The overall prioritization workflow and overlap between evidence categories are shown in Supplementary Figure S1.

##### *Supplementary Methods 1.3. Gene-set association analysis of transcription-related panels*

Gene-set association analyses were conducted with MAGMA v1.10 (de Leeuw et al., 2015) and summary statistics from the SZ GWAS reported by Trubetskoy et al. (2022). GWAS data were harmonized with the European subset of the 1000 Genomes Project Phase 3 reference panel aligned to GRCh37/hg19.

SNPs were assigned to genes using an annotation window extending 35 kb upstream and 10 kb downstream of each gene. The extended major histocompatibility complex region on chromosome 6 (25-35 Mb) was removed because of its complex linkage disequilibrium structure. For each gene-set analysis, the full predefined gene lists were initially considered. Only autosomal genes and represented in the MAGMA gene annotation after MHC exclusion were retained. Consequently, the number of genes analyzed could be lower than the original size of the corresponding gene set.

Gene-level statistics were calculated by aggregating the association signal of SNPs assigned to each gene, with linkage disequilibrium estimated using the European 1000 Genomes reference panel. Competitive analyses tested whether genes within each TF or TM panel showed stronger SZ association signals than the remaining genes with available MAGMA gene-level results after the same filtering steps. The standard MAGMA framework accounted for gene size and gene density, while correlations between genes arising from linkage disequilibrium were incorporated through the gene–gene correlation matrix.

To complement the competitive analysis, empirical significance was assessed using 1,000 matched random gene sets per panel (Wang et al., 2011). The sampling universe comprised genes with available MAGMA gene-level results after MHC exclusion. Genes were ranked by the number of SNPs contributing to their gene-level analysis (NSNPS) and divided into ten approximately equal-sized strata. For each random set, genes were sampled without replacement from outside the tested panel, preserving the number of panel genes in each stratum. This procedure matched random sets to the observed panel for gene-set size, and the distribution of SNP counts per gene.

Each random set was analyzed using the same competitive procedure and gene-level results as the observed panel. Empirical p-values were calculated as $(b + 1) / (R + 1)$, where $b$ was the number of random sets with a regression coefficient ($\beta$) greater than or equal to that of the observed panel, and $R$ was the number of random sets (1,000).

##### *Supplementary Methods 1.4. Stratification of TF and TM sets according to developmental brain expression*

The developmental stratification followed the approach described previously (Riquelme-Alacid et al., 2026), adapted here to the TF and TM panels. Transcriptomic data extracted from all brain regions available at the Atlas of the Developing Human Brain (BrainSpan, www.brainspan.org) were used to classify transcription-related genes according to prenatal or postnatal brain expression. BrainSpan includes postmortem human brain samples from 57 donors across prenatal, childhood, adolescent, and adult stages, with expression data generated using RNA sequencing and microarray platforms (Kang et al., 2011; Sunkin et al., 2013).

Developmental expression was evaluated using the BrainSpan differential expression tool. Prenatal stages were defined as 8-38 post-conception weeks (pcw), whereas postnatal stages covered the period from birth to 40 years. Genes differentially expressed between these two developmental periods at $p < 5 \times 10^{-8}$ were retained. This comparison identified 10,201 genes classified as prenatally differentially expressed and 9,826 genes classified as postnatally differentially expressed.

The prenatal and postnatal BrainSpan gene lists were then intersected with the TF and the TM sets, generating four developmental subsets: prenatal TF (preTF; $n = 828$), postnatal TF (postTF, $n = 249$), prenatal TM (preTM, $n = 271$) and postnatal TM (postTM, $n = 85$). The autosomal genes included in each subset are provided in Supplementary Tables S4a-S4d.

#### *Supplementary Methods 1.5: PGS calculation, threshold selection, and functional annotation of TM PGS thresholds*

##### *1.5.1 PGS calculation and threshold selection*

PGS were calculated using PLINK 1.9 (Chang et al., 2015) and the clumping and thresholding (C + T) approach (Privé et al., 2019). Linkage disequilibrium clumping was performed using the European population from the 1000 Genomes Project Phase 3 as the reference panel, with an $r^2$ threshold of 0.5 and 250 kb windows. For each gene panel, PGS were generated across 13 GWAS p-value thresholds, ranging from $5 \times 10^{-8}$ to 1.0 ($5 \times 10^{-8}$; $5 \times 10^{-7}$; $5 \times 10^{-6}$; $5 \times 10^{-5}$; $5 \times 10^{-4}$; $5 \times 10^{-3}$; 0.05; 0.1; 0.2; 0.3; 0.4; 0.5 and 1.0).

For each panel, the association between each threshold-specific PGS and SZ status was first evaluated using unadjusted binary logistic regression models. Threshold performance was assessed according to nominal p-value and Nagelkerke’s pseudo-$R^2$ (Supplementary Figure S2). The leading threshold for each panel was subsequently evaluated in models adjusted for age, sex, and the first four ancestry principal components. For the TM panel, two candidate thresholds identified during screening were retained for additional evaluation because they differed substantially in gene coverage.

##### *1.5.2 Functional annotation profiling of genes represented by TM PGS thresholds*

The TM005 gene set comprised TM genes harboring SNPs retained at the GWAS p-value threshold of $p < 0.05$, whereas the TM5e-3 genes set comprised TM genes harboring SNPs retained at $p < 5 \times 10^{-3}$. An additional set included genes represented in TM005 but not in TM5e-3. These threshold-specific sets correspond to subsets of the complete TM panel rather than independent gene panels.

GO Biological Process (GO:BP), GO Molecular Function (GO:MF), and Reactome over-representation analyses were performed separately for TM005 and TM5e-3. GO analyses were performed using clusterProfiler (Yu, 2024) and org.Hs.eg.db, whereas Reactome analyses were conducted using ReactomePA (Yu and He, 2016). Entrez identifiers were used as input. No custom background universe was specified; therefore, each analysis used the annotated gene universe available in the corresponding database. Terms were retained when both nominal and Benjamini–Hochberg-adjusted p-values were $< 0.001$ and $q < 0.05$. Functional categories containing fewer than two or more than 500 genes were excluded.

To assess whether broadening the threshold introduced genes with a different functional composition, the genes added only at $p < 0.05$ were compared with those retained at $p < 5 \times 10^{-3}$ using two-sided Fisher’s exact tests for each GO:BP, GO:MF and Reactome category. Because TM5e-3 was fully contained within TM005, the Fisher analyses compared two non-overlapping groups: genes represented only in TM005, and genes represented in TM5e-3. Functional terms were defined from the annotations available for genes in the complete TM005 set. Only genes with valid Entrez identifiers were included, and terms represented by fewer than two genes across both groups were excluded. Two-sided Fisher’s exact tests were performed for each term and p-values were adjusted separately within each annotation source using the Benjamini–Hochberg method. Haldane–Anscombe-corrected $\log_2$ odds ratios were calculated to indicate the direction and magnitude of differences in term representation. These analyses were interpreted as an exploratory functional evaluation of the gene content represented at each PGS threshold.

#### *Supplementary Methods 6. BioGRID connectivity analysis between transcriptional modulators and symptom-related genes.*

##### a) *Curation of symptom-related gene sets.*

To the best of our knowledge, no established and consistently replicated gene sets specifically associated with the positive and negative symptom dimensions of SZ were available at the time of the search. Therefore, a targeted literature search was conducted in July 2026 across publicly available Psychiatric Genomics Consortium resources, the NHGRI-EBI GWAS Catalog and PubMed using combinations of the next terms: “schizophrenia”, “positive symptoms”, “negative symptoms”, “PANSS”, “gene”, “genetic association”, “GWAS”, and “meta-analysis”. The search focused on human studies reporting gene- or variant-level genetic associations explicitly related to positive or negative symptom dimensions. Edwards et al. (2016) and Xavier and Vorderstrasse (2017). were identified as suitable sources providing extractable symptom-related genetic evidence.

From Edwards et al. (2016), all genes showing gene-based association with either symptom dimension at $q < 0.05$ were retained. From Xavier and Vorderstrasse (2017), selection was restricted to genes and variants listed under the “Genetic Association” or “Gene Association” columns of the corresponding negative- and positive-symptom tables. Entries supported exclusively by pharmacogenetic or treatment-response studies, gene expression, transcriptomic or proteomic analyses, imaging genetics, animal models, cognition, general clinical severity, or overall SZ susceptibility were excluded. Where the phenotype or evidence category could not be determined unambiguously from the tables, the cited study was examined; entries that could not be confidently assigned to the relevant symptom dimension were not retained.

Reported symbols were mapped to current HGNC-approved nomenclature, aliases referring to the same gene collapsed, and loci containing more than one gene were separated into individual symbols. Genes associated with both symptom domains were retained in both lists. The resulting curated sets comprised 17 positive and 20 negative symptom-related genes, corresponding to 34 unique genes. BDNF, COMT and MIR137HG were shared between the two domains. Reported and current symbols, source, Entrez Gene ID, symptom domain, and BioGRID representation are documented in Supplementary Table S5.

##### b) *BioGRID processing and observed connectivity.*

Physical interaction data were obtained from BioGRID release 5.0.258, compiled on May 25, 2026, which contains curated interaction data processed prior to that date (Stark et al., 2006). Records were restricted to interactions classified by BioGRID as physical and involving two human interactors (NCBI Taxonomy ID 9606). Official gene symbols were converted to uppercase; self-interactions were removed and duplicated undirected pairs arising from multiple experiments or publications collapsed so that each gene pair was represented by a single edge. These edges were treated as first-order physical associations directly connecting the two gene sets within the network, but not necessarily as evidence of direct molecular binding.

33 of the 34 curated genes were represented in the resulting human physical interaction network. MIR137HG was not represented and was therefore excluded from connectivity testing, leaving 16 positive and 19 negative symptom-related genes. Autosomal genes from the complete TM ($n = 417$), preTM ($n = 256$) and postTM ($n = 80$) panels were represented. Observed connectivity was defined as the number of unique physical interaction edges linking genes in each symptom-related set to genes in the corresponding TM panel.

c) *Permutation analysis*

For the complete TM panel, observed connectivity was evaluated against 10,000 random non-TM BioGRID gene sets of equivalent size matched to the TM panel according to network degree. Degree was calculated from the complete undirected human physical interaction network, and genes were grouped using base-2 logarithmic degree bins, corresponding to degrees 1, 2-3, 4-7, 8-15, and successive doubling intervals. Each random set contained the same number of genes from each degree bin as the observed TM panel. Genes belonging to the complete TM panel or to the symptom-related set under evaluation were excluded from the corresponding sampling pool.

For preTM and postTM analyses, the observed interaction counts were compared with null distributions generated from 10,000 random subsets of equivalent size sampled without replacement from the complete TM panel. This strategy tested whether connectivity was preferentially concentrated within either temporal subset relative to the overall TM background.

One-sided empirical p-values for enrichment were calculated as:

$$\text{p-empirical} = (b+1) / (N+1),$$

where $b$ is the number of permutations with an interaction count equal to or greater than the observed count and $N=10,000$. The six empirical p-values were corrected collectively using the Benjamini–Hochberg false discovery rate procedure.

All analyses were performed in R. BioGRID interaction data were downloaded and processed as described above. Network construction and degree calculations were conducted using igraph and the descriptive network visualization was generated using ggraph and ggplot2.

### 1. Supplementary Figures

#### Supplementary Figure S1.

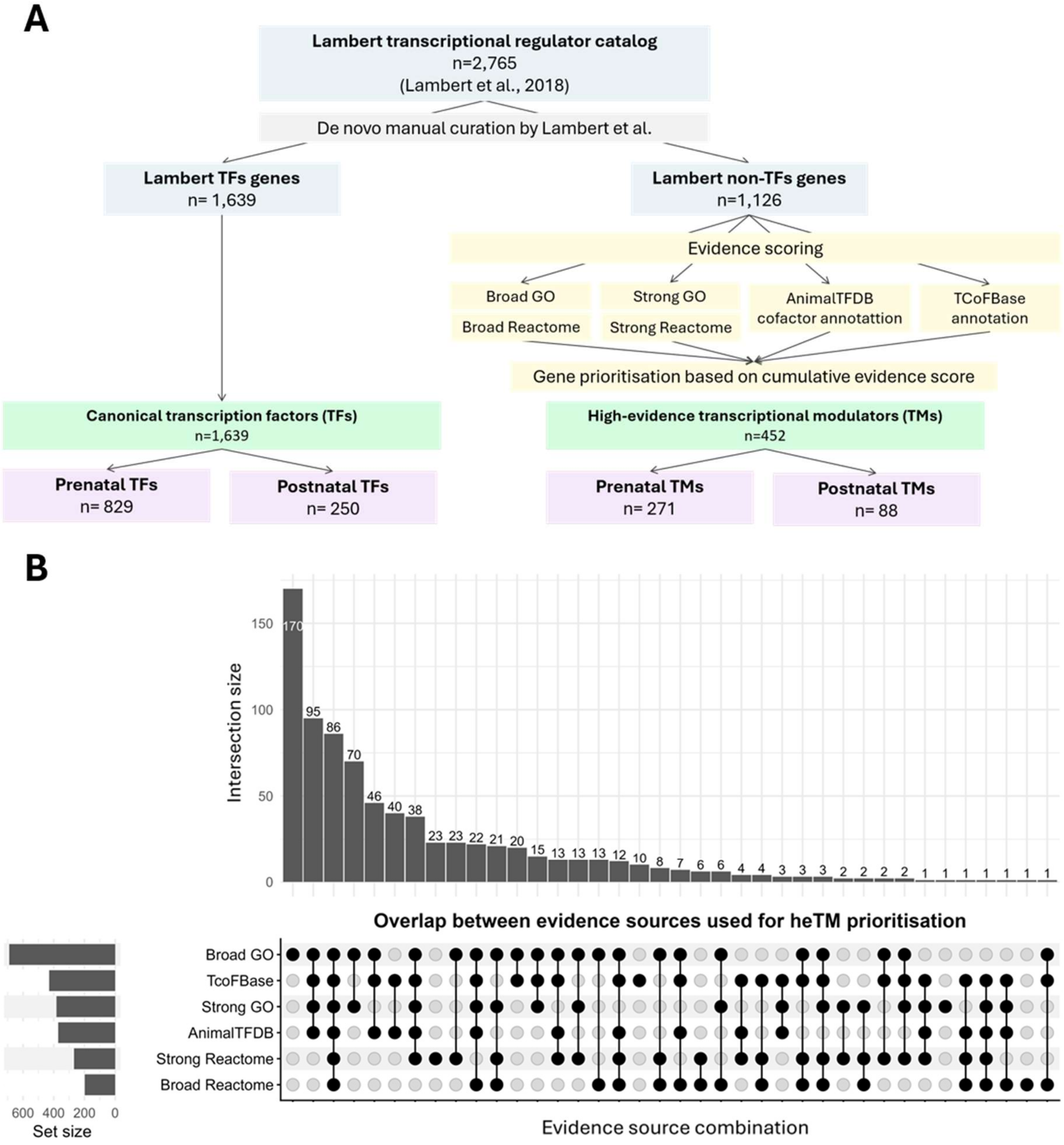


**Supplementary Figure S1. Definition and prioritization of transcriptional regulator gene sets**. **(A)** Schematic workflow showing the use of Lambert TF genes as canonical transcription factors (TFs) and the prioritization of high-evidence transcriptional modulators (TMs) from Lambert non-TF genes. The initial catalog comprised 2,765 genes from Lambert et al. (2018), which were manually curated and reclassified into TF genes and non-TF genes. Lambert TF genes were retained as canonical transcription factors (TFs, n = 1 639). Lambert non-TF genes (n = 1 126) were prioritized using a cumulative evidence-scoring system integrating evidence from broad GO and Reactome terms (+0.5 each), strong GO and Reactome terms (+1 each), AnimalTFDB cofactor annotation (+1), and TcoFBase annotation (+1). Genes were stratified according to their cumulative score and the presence of direct evidence. The evidence set, defined by a score ≥2 and at least one direct evidence source, was selected as the transcriptional modulator set for downstream analyses (TMs; n = 430). Both TFs and TMs were subsequently stratified according to prenatal and postnatal brain expression patterns, yielding prenatal TFs (n = 807), postnatal TFs (n = 243), prenatal TMs (n = 256), and postnatal TMs (n = 80). **(B)** UpSet plot showing the overlap between the evidence categories used for prioritization of Lambert non-TF genes. Upper bars indicate the number of genes in each exact category intersection, whereas lateral bars indicate the total number of genes included in each evidence category.

### Supplementary Figure S2

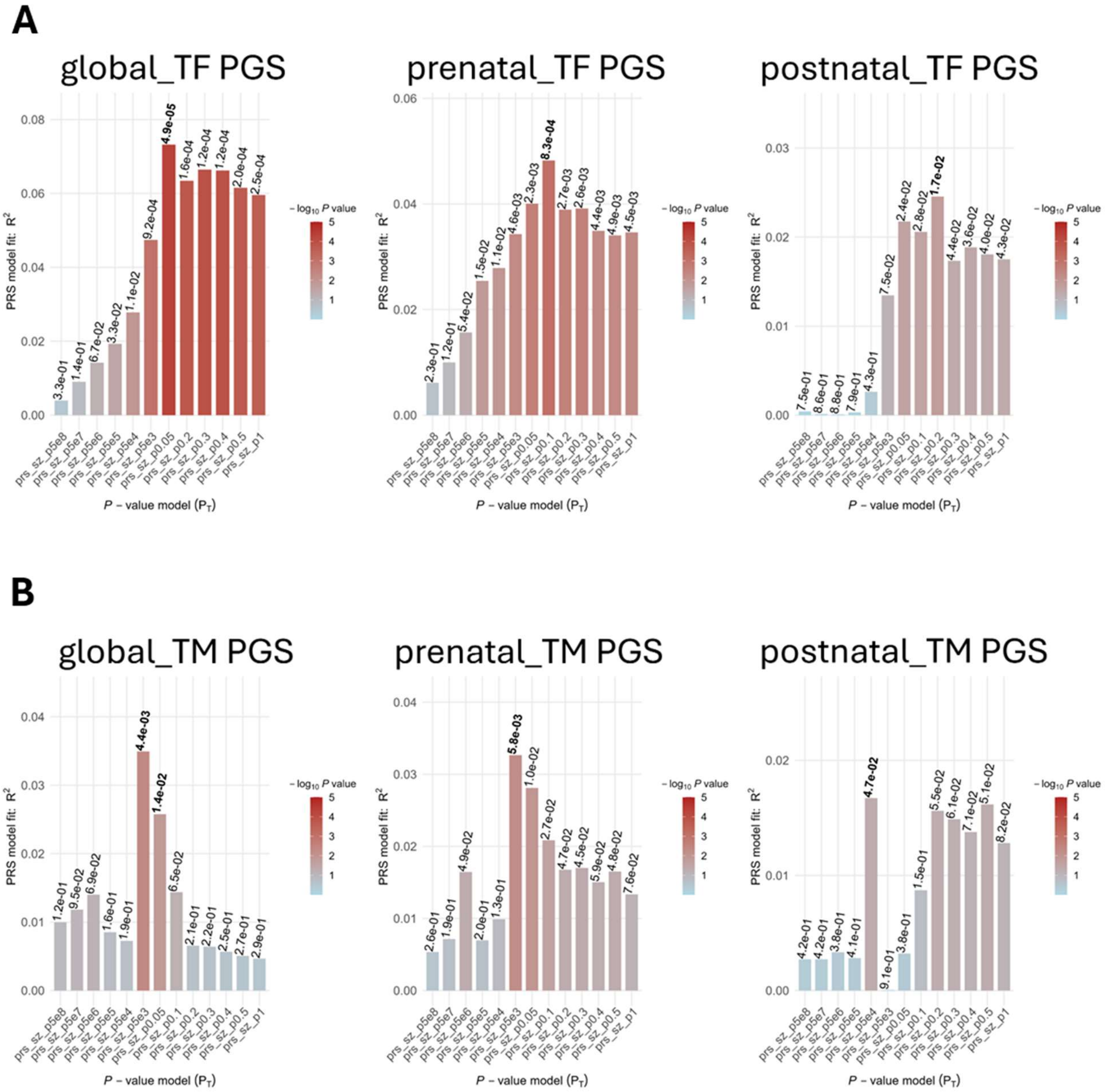



**Supplementary Figure S2. PGS threshold selection for canonical transcription factor and high-evidence transcriptional modulator gene sets.** Bar plots showing the fit of case-control status prediction models across PGS p-value thresholds **(A)** global transcription factor set (Global TF PGS) and its prenatal (prenatal TF PGS) and postnatal (postnatal TF PGS) subsets. **(B)** global high-evidence transcriptional modulator set (TM PGS) and its prenatal (prenatal TM PGS) and postnatal (postnatal TM PGS) subsets. Bars represent the model fit $R^2$ obtained for each PGS threshold. Colour intensity indicates the $-\log10$ model p-value, with darker red bars reflecting stronger statistical evidence. Values above bars indicate the nominal p-value for the association between each PGS and schizophrenia status at the corresponding threshold.

Abbreviations: PGS, polygenic risk score; TF, canonical transcription factors; TM, high-evidence transcriptional modulators.

### Supplementary Figure S3

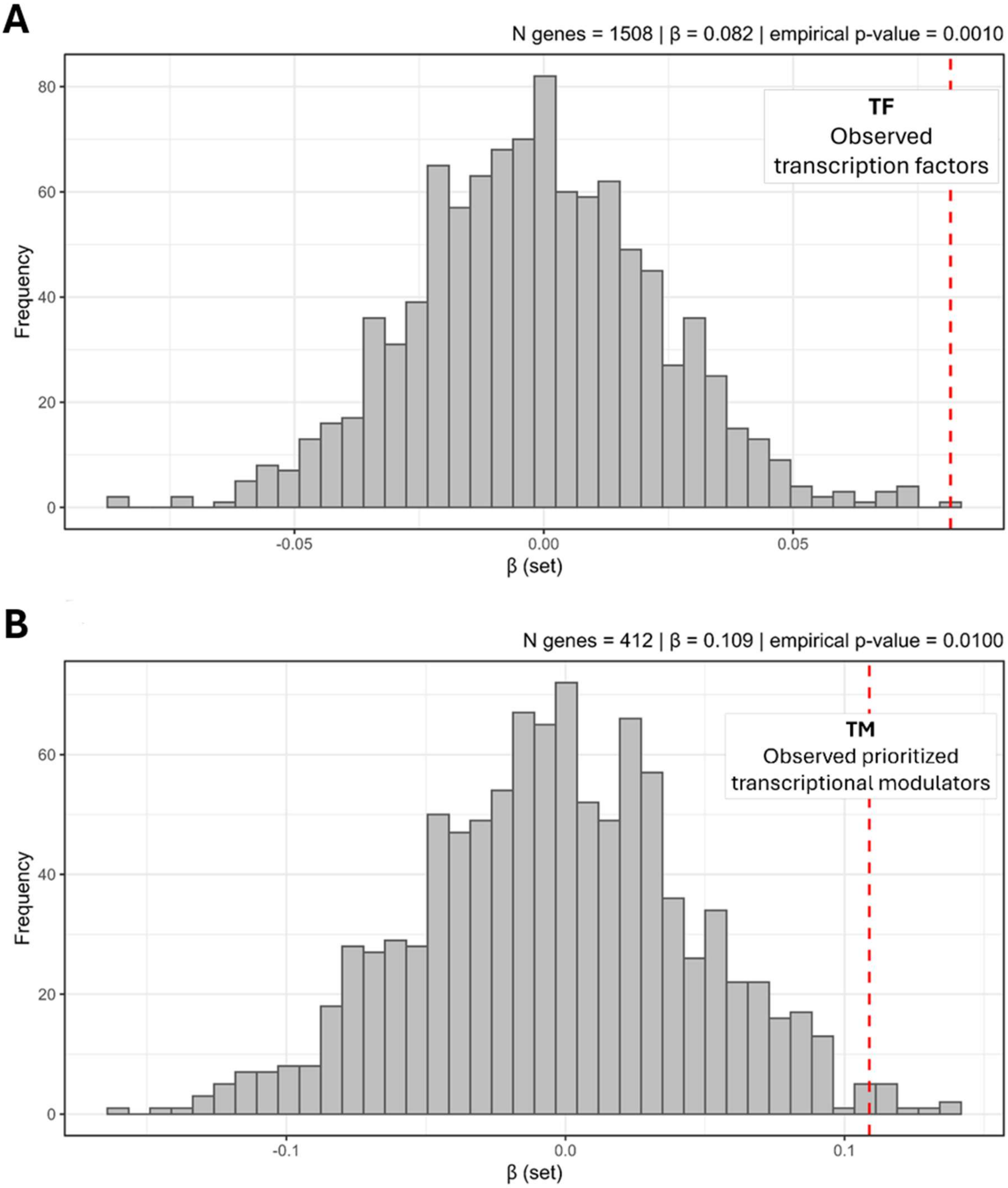


**Supplementary Figure S3. Competitive gene-set association analysis of transcriptional regulatory gene sets in schizophrenia.** Competitive gene-set association analysis performed with MAGMA using schizophrenia GWAS summary statistics from Trubetskoy et al. (2022). **(A)** Canonical transcription factor set defined from Lambert et al. (2018). **(B)** High-evidence candidate transcriptional modulator set derived from Lambert genes not classified as transcription factors. For each panel, the observed gene-set effect size $\beta$ is shown as a red dashed vertical line and compared with the null distribution obtained from 1,000 matched random gene sets. Matched sets were generated to preserve gene-set size, gene length and SNP density. The observed beta value, empirical p-values and the number of genes retained in the MAGMA analysis are shown above each plot.

### Supplementary Figure S4

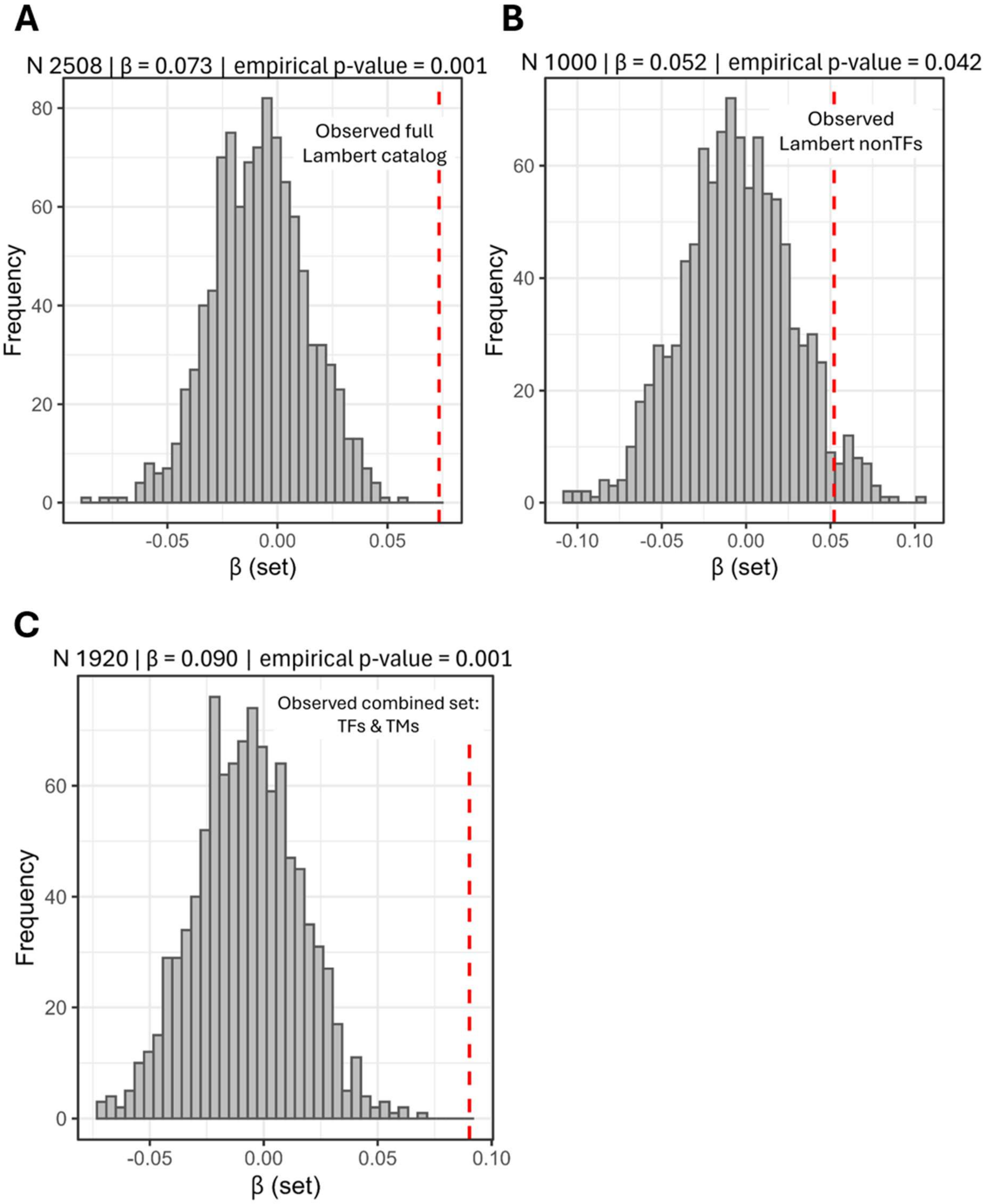


**Supplementary Figure S4. Sensitivity competitive gene-set association analyses in schizophrenia.** Competitive gene-set association analyses performed with MAGMA using schizophrenia GWAS summary statistics from Trubetskoy et al. (2022). **(A)** Lambert transcriptional regulator catalogue. **(B)** Lambert genes not classified as transcription factors. **(C)** Combined set including canonical TFs and high-evidence TMs. For each panel, the red dashed line indicates the observed gene-set $\beta$, compared against the null distribution obtained from 1,000 matched random gene sets. Matched sets were generated to preserve gene-set size, gene length and SNP density. The annotation above each plot reports the observed $\beta$, empirical FDR, and the number of genes retained in the MAGMA analysis.

### Supplementary Figure S5

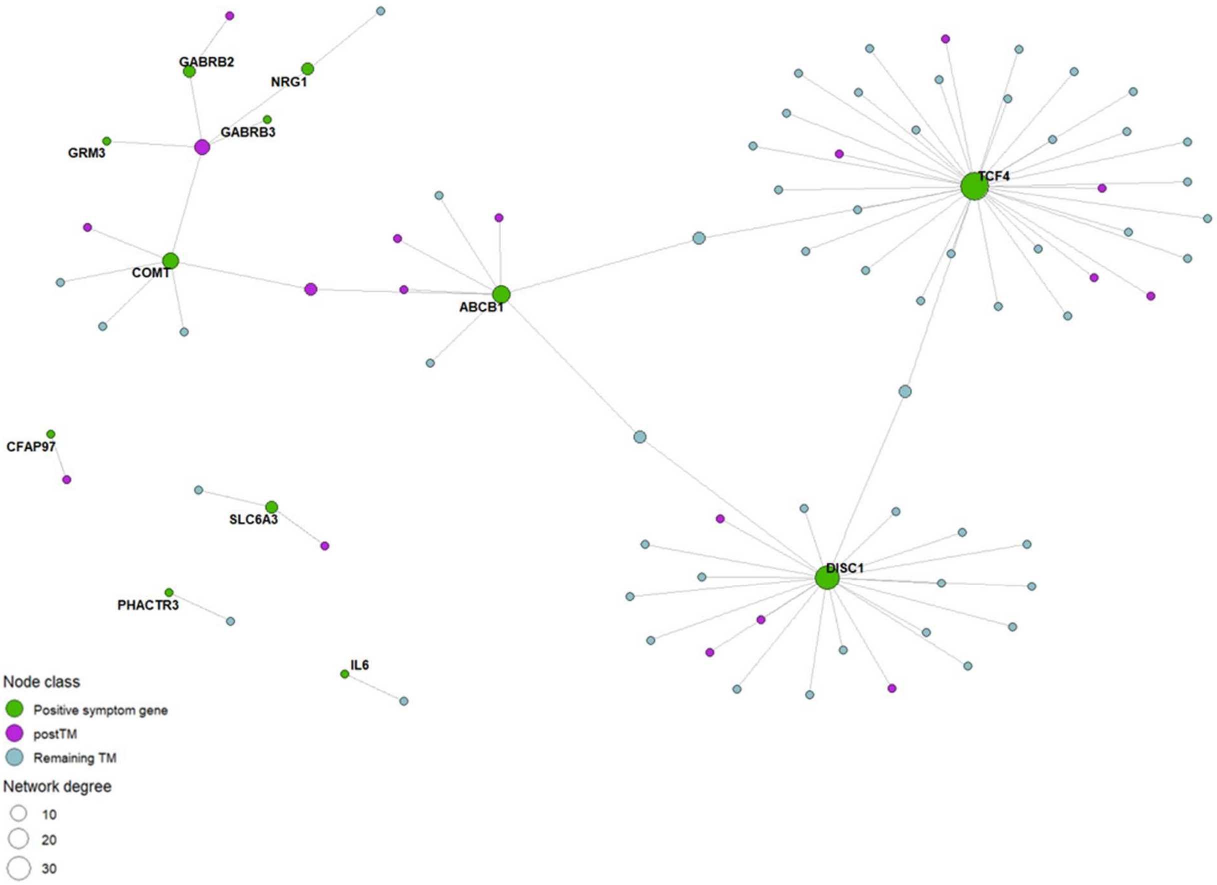


**Supplementary Figure S5. BioGRID physical interaction network between positive symptom-related genes and transcriptional modulators.** The network shows unique direct human physical interactions identified in BioGRID between genes previously associated with positive symptoms of schizophrenia and genes in the complete TM panel. Each node represents a gene, and each edge represents a direct physical interaction. Node size reflects degree within the displayed network. Colors distinguish positive symptom-related genes, postTM genes, and remains TM genes. The latter category includes preTM genes and TMs not assigned to the postTM subset. Only genes participating in at least one interaction are shown, and only positive symptom-related genes are labelled to preserve readability. NRG1, which also belongs to the preTM panel, is represented as a positive symptom-related gene. The network provides a descriptive representation of the interactions underlying the connectivity analyses summarized in Supplementary Table S9.

Abbreviations: TM, transcriptional modulator; preTM, prenatally overexpressed transcriptional modulator; postTM, postnatally overexpressed transcriptional modulator,

#### 3. Supplementary Tables

**Supplementary Table S8. Incremental contributions and interaction between TF- and TM-based PGS in relation to SZ status.**

| Base model | Extended model | Base model Nagelkerke pseudo-$R^2$ | Extended model Nagelkerke pseudo-$R^2$ | ΔNagelkerke pseudo-$R^2$ | LRT $\chi^2$ | df | LRT p-value |
| --- | --- | --- | --- | --- | --- | --- | --- |
| Covariates + PGS-TF | Base model + PGS-TM | 0.144 | 0.181 | 0.037 | 7.605 | 1 | **0.0058** |
| Covariates + PGS-TM | Base model + PGS-TF | 0.117 | 0.181 | 0.064 | 12.913 | 1 | **<0.001** |
| Covariates + PGS-TF + PGS-TM | Base model + interaction term | 0.181 | 0.196 | 0.015 | 3.189 | 1 | 0.0742 |

Covariate-adjusted logistic regression models were compared using likelihood ratio tests. The first two comparisons assessed whether TF-PGS and TM-PGS improved model fit beyond the other score. The third comparison assessed whether adding the TF-PGS x TM-PGS interaction improved a model containing both main effects. All models were adjusted for sex, age, and the first four ancestry principal components. Nagelkerke pseudo-$R^2$ is reported for the base and extended models, together with the corresponding change in pseudo-$R^2$. Boldface indicates $p < 0.05$.

*Abbreviations*: PGS, polygenic score; TF, transcription factor; TM, transcriptional modulator; df, degrees of freedom; LRT, likelihood ratio test.

**Supplementary Table S9. Association between TFs-derived polygenic risk score and PANSS symptom scores.**

| PGS | Clinical variables | Model summary | | Coefficients of the variable of interest (PGS) | | | | |
|---|---|---|---|---|---|---|---|---|
| | | adj. $R^2$ | $\Delta R^2$ | B (SE) | Std. β | 95% CI | p-value | $FDR_{pval}$ |
| TF | PANSS_P | ns | ns | ns | ns | ns | 0.280 | ns |
| | PANSS_N | ns | ns | ns | ns | ns | 0.689 | ns |
| | PANSS_PG | ns | ns | ns | ns | ns | 0.555 | ns |
| preTF | PANSS_P | ns | ns | ns | ns | ns | 0.356 | ns |
| | PANSS_N | ns | ns | ns | ns | ns | 0.683 | ns |
| | PANSS_PG | ns | ns | ns | ns | ns | 0.460 | ns |
| postTF | PANSS_P | ns | ns | ns | ns | ns | 0.325 | ns |
| | PANSS_N | ns | ns | ns | ns | ns | 0.825 | ns |
| | PANSS_PG | ns | ns | ns | ns | ns | 0.893 | ns |

Multiple linear regression models assessing the association between TF-derived PRSs and PANSS symptom scores in the SZ group. All models included age, sex, the first four ancestry principal components, chlorpromazine equivalent dose, and illness duration as covariates. No significant associations were observed for the global, prenatal, or postnatal TF-derived PRSs. FDR correction was not shown because no nominal associations were detected.

*Abbreviations*: PRS, polygenic risk score; TFs, transcription factors; PANSS, Positive and Negative Syndrome Scale; _P, positive subscale; _N, negative subscale; _PG, general psychopathology subscale; _T, total PANSS score; CPZ, chlorpromazine equivalent dose; B(SE), unstandardized regression coefficient with standard error; Std. β, standardized beta coefficient; CI, confidence interval; ns, not significant.

**Supplementary Table S10. BioGRID connectivity analyses between symptom-related genes and TM.**

| Comparison | Observed edges | Mean permuted edges | SD permuted edges | Empirical p-value | $FDR_{pval}$ |
| --- | --- | --- | --- | --- | --- |
| *All TM vs degree-matched non-TM BioGRID genes* | | | | | |
| Positive symptom genes vs all TM | 81 | 63.70 | 7.58 | 0.016 | **0.047*** |
| Negative symptom genes vs all TM | 108 | 136.87 | 9.91 | 0.999 | 0.999 |
| Prenatal TM vs random subsets of the complete TM panel | | | | | |
| Positive symptom genes vs preTM | 50 | 49.80 | 4.65 | 0.533 | 0.640 |
| Negative symptom genes vs preTM | 69 | 66.40 | 6.07 | 0.373 | 0.640 |
| Postnatal TM vs random subsets of the complete TM panel | | | | | |
| Positive symptom genes vs postTM | 25 | 15.60 | 3.77 | 0.015 | **0.047*** |
| Negative symptom genes vs postTM | 21 | 20.70 | 4.93 | 0.501 | 0.640 |

Direct human physical interactions were assessed between genes associated with the positive or negative symptom dimensions of schizophrenia (Edwards et al., 2016; Xavier and Vorderstrasse, 2017) and the complete TM panel or its prenatal and postnatal subsets. Genes associated with both symptom domains were included in both lists. MIR137HG was excluded from the connectivity analyses because it was not represented in the BioGRID physical interaction network. Observed edges represent unique direct physical interactions. For the complete TM panel, the null distribution was generated using 10,000 random non-TM BioGRID gene sets of equivalent size matched by connectivity degree. For preTM and postTM, 10,000 random subsets of equivalent size were drawn from the complete TM panel. Empirical one-sided p-values were calculated as the proportion of permutations with an interaction count equal to or greater than the observed value. BH-FDR correction was applied across the six comparisons. The significance results are shown in bold. *$p<0.05$

*Abbreviations*: TM, transcriptional modulators; preTM, prenatally overexpressed transcriptional modulators; postTM, postnatally overexpressed transcriptional modulators; SD, standard deviation; $FDR_{pval}$, Benjamini-Hochberg false discovery rate.

### 4. Supplementary Reference


Carbon, S., Dietze, H., Lewis, S.E., Mungall, C.J., Munoz-Torres, M.C., Basu, S., Chisholm, R.L., Dodson, R.J., Fey, P., Thomas, P.D., Mi, H., Muruganujan, A., Huang, X., Poudel, S., Hu, J.C., Aleksander, S.A., McIntosh, B.K., Renfro, D.P., Siegele, D.A., Antonazzo, G., Attrill, H., Brown, N.H., Marygold, S.J., Mc-Quilton, P., Ponting, L., Millburn, G.H., Rey, A.J., Stefancsik, R., Tweedie, S., Falls, K., Schroeder, A.J., Courtot, M., Osumi-Sutherland, D., Parkinson, H., Roncaglia, P., Lovering, R.C., Foulger, R.E., Huntley, R.P., Denny, P., Campbell, N.H., Kramarz, B., Patel, S., Buxton, J.L., Umrao, Z., Deng, A.T., Alrohaif, H., Mitchell, K., Ratnaraj, F., Omer, W., Rodríguez-López, M., C. Chibucos, M., Giglio, M., Nadendla, S., Duesbury, M.J., Koch, M., Meldal, B.H.M., Melidoni, A., Porras, P., Orchard, S., Shrivastava, A., Chang, H.Y., Finn, R.D., Fraser, M., Mitchell, A.L., Nuka, G., Potter, S., Rawlings, N.D., Richardson, L., Sangrador-Vegas, A., Young, S.Y., Blake, J.A., Christie, K.R., Dolan, M.E., Drabkin, H.J., Hill, D.P., Ni, L., Sitnikov, D., Harris, M.A., Hayles, J., Oliver, S.G., Rutherford, K., Wood, V., Bahler, J., Lock, A., De Pons, J., Dwinell, M., Shimoyama, M., Laulederkind, S., Hayman, G.T., Tutaj, M., Wang, S.J., D’Eustachio, P., Matthews, L., Balhoff, J.P., Balakrishnan, R., Binkley, G., Cherry, J.M., Costanzo, M.C., Engel, S.R., Miyasato, S.R., Nash, R.S., Simison, M., Skrzypek, M.S., Weng, S., Wong, E.D., Feuermann, M., Gaudet, P., Berardini, T.Z., Li, D., Muller, B., Reiser, L., Huala, E., Argasinska, J., Arighi, C., Auchincloss, A., Axelsen, K., Argoud-Puy, G., Bateman, A., Bely, B., Blatter, M.C., Bonilla, C., Bougueleret, L., Boutet, E., Breuza, L., Bridge, A., Britto, R., Hye- A-Bye, H., Casals, C., Cibrian-Uhalte, E., Coudert, E., Cusin, I., Duek-Roggli, P., Estreicher, A., Famiglietti, L., Gane, P., Garmiri, P., Georghiou, G., Gos, A., Gruaz-Gumowski, N., Hatton-Ellis, E., Hinz, U., Holmes, A., Hulo, C., Jungo, F., Keller, G., Laiho, K., Lemercier, P., Lieberherr, D., Mac- Dougall, A., Magrane, M., Martin, M.J., Masson, P., Natale, D.A., O’Donovan, C., Pedruzzi, I., Pichler, K., Poggioli, D., Poux, S., Rivoire, C., Roechert, B., Sawford, T., Schneider, M., Speretta, E., Shypitsyna, A., Stutz, A., Sundaram, S., Tognolli, M., Wu, C., Xenarios, I., Yeh, L.S., Chan, J., Gao, S., Howe, K., Kishore, R., Lee, R., Li, Y., Lomax, J., Muller, H.M., Raciti, D., Van Auken, K., Berriman, M., Stein, Paul Kersey, L., W. Sternberg, P., Howe, D., Westerfield, M., 2017. Expansion of the gene ontology knowledgebase and resources: The gene ontology consortium. Nucleic Acids Res. 45, D331–D338. https://doi.org/10.1093/nar/gkw1108

Chang, C.C., Chow, C.C., Tellier, L.C., Vattikuti, S., Purcell, S.M., Lee, J.J., 2015. Second-generation PLINK: rising to the challenge of larger and richer datasets. Gigascience 4, 7. https://doi.org/10.1186/s13742-015-0047-8

de Leeuw, C.A., Mooij, J.M., Heskes, T., Posthuma, D., 2015. MAGMA: generalized gene-set analysis of GWAS data. PLoS Comput. Biol. 11, e1004219. https://doi.org/10.1371/journal.pcbi.1004219

Edwards, A.C., Bigdeli, T.B., Docherty, A.R., Bacanu, S., Lee, D., de Candia, T.R., Moscati, A., Thiselton, D.L., Maher, B.S., Wormley, B.K., Walsh, D., O’Neill, F.A., Kendler, K.S., Riley, B.P., Fanous, A.H., 2016. Meta-analysis of Positive and Negative Symptoms Reveals Schizophrenia Modifier Genes. Schizophr. Bull. 42, 279–287. https://doi.org/10.1093/schbul/sbv119

Huber, W., Carey, V.J., Gentleman, R., Anders, S., Carlson, M., Carvalho, B.S., Bravo, H.C., Davis, S., Gatto, L., Girke, T., Gottardo, R., Hahne, F., Hansen, K.D., Irizarry, R.A., Lawrence, M., Love, M.I., MacDonald, J., Obenchain, V., Oleś, A.K., Pagès, H., Reyes, A., Shannon, P., Smyth, G.K., Tenenbaum, D., Waldron, L., Morgan, M., 2015. Orchestrating high-throughput genomic analysis with Bioconductor. Nat. Methods 12, 115–121. https://doi.org/10.1038/nmeth.3252

Kang, H.J., Kawasawa, Y.I., Cheng, F., Zhu, Y., Xu, X., Li, M., Sousa, A.M.M., Pletikos, M., Meyer, K.A., Sedmak, G., Guennel, T., Shin, Y., Johnson, M.B., Krsnik, Z., Mayer, S., Fertuzinhos, S., Umlauf, S., Lisgo, S.N., Vortmeyer, A., Weinberger, D.R., Mane, S., Hyde, T.M., Huttner, A., Reimers, M., Kleinman, J.E., Sestan, N., 2011. Spatio-temporal transcriptome of the human brain. Nature 478, 483–489. https://doi.org/10.1038/nature10523

Lambert, S.A., Jolma, A., Campitelli, L.F., Das, P.K., Yin, Y., Albu, M., Chen, X., Taipale, J., Hughes, T.R., Weirauch, M.T., 2018. The Human Transcription Factors. Cell 172, 650–665.

https://doi.org/10.1016/j.cell.2018.01.029

Milacic, M., Beavers, D., Conley, P., Gong, C., Gillespie, M., Griss, J., Haw, R., Jassal, B., Matthews, L., May, B., Petryszak, R., Ragueneau, E., Rothfels, K., Sevilla, C., Shamovsky, V., Stephan, R., Tiwari, K., Varusai, T., Weiser, J., Wright, A., Wu, G., Stein, L., Hermjakob, H., D’Eustachio, P., 2024. The Reactome Pathway Knowledgebase 2024. Nucleic Acids Res. 52, D672–D678. https://doi.org/10.1093/nar/gkad1025

Privé, F., Vilhjálmsson, B.J., Aschard, H., Blum, M.G.B., 2019. Making the Most of Clumping and Thresholding for Polygenic Scores. Am. J. Hum. Genet. 105, 1213–1221. https://doi.org/10.1016/j.ajhg.2019.11.001

Riquelme-Alacid, G., Guardiola-Ripoll, M., Almodóvar-Payá, C., Herrera-Escartín, D., Hostalet, N., Rodriguez-Cano, E., Salvador, R., Sarró, S., Guerrero-Pedraza, A., Salavert, J., Torres, L., Arévalo, A., Madre, M., Pomarol-Clotet, E., Ramos, B., Fatjó-Vilas, M., 2026. Polygenic burden of ubiquitin system genes in schizophrenia: focus on prenatal neurodevelopment. medRxiv 2026.07.28.26359147. https://doi.org/10.64898/2026.07.28.26359147

Shen, W.-K., Chen, S.-Y., Gan, Z.-Q., Zhang, Y.-Z., Yue, T., Chen, M.-M., Xue, Y., Hu, H., Guo, A.-Y., 2023. AnimalTFDB 4.0: a comprehensive animal transcription factor database updated with variation and expression annotations. Nucleic Acids Res. 51, D39–D45. https://doi.org/10.1093/nar/gkac907

Stark, C., Breitkreutz, B.-J., Reguly, T., Boucher, L., Breitkreutz, A., Tyers, M., 2006. BioGRID: a general repository for interaction datasets. Nucleic Acids Res. 34, D535-9. https://doi.org/10.1093/nar/gkj109

Sunkin, S.M., Ng, L., Lau, C., Dolbeare, T., Gilbert, T.L., Thompson, C.L., Hawrylycz, M., Dang, C., 2013. Allen Brain Atlas: an integrated spatio-temporal portal for exploring the central nervous system. Nucleic Acids Res. 41, D996–D1008. https://doi.org/10.1093/nar/gks1042

Wang, L., Jia, P., Wolfinger, R.D., Chen, X., Zhao, Z., 2011. Gene set analysis of genome-wide association studies: methodological issues and perspectives. Genomics 98, 1–8. https://doi.org/10.1016/j.ygeno.2011.04.006

Xavier, R.M., Vorderstrasse, A., 2017. Genetic Basis of Positive and Negative Symptom Domains in Schizophrenia. Biol. Res. Nurs. 19, 559–575. https://doi.org/10.1177/1099800417715907

Yu, G., 2024. Thirteen years of clusterProfiler. Innov. (Cambridge 5, 100722. https://doi.org/10.1016/j.xinn.2024.100722

Yu, G., He, Q.-Y., 2016. ReactomePA: an R/Bioconductor package for reactome pathway analysis and visualization. Mol. Biosyst. 12, 477–479. https://doi.org/10.1039/c5mb00663e

Zhang, Yuexin, Song, C., Zhang, Yimeng, Wang, Y., Feng, C., Chen, J., Wei, L., Pan, Q., Shang, D., Zhu, Y., Zhu, J., Fang, S., Zhao, J., Yang, Y., Zhao, X., Xu, X., Wang, Q., Guo, J., Li, C., 2022. TcoFBase: a comprehensive database for decoding the regulatory transcription co-factors in human and mouse. Nucleic Acids Res. 50, D391–D401. https://doi.org/10.1093/nar/gkab950
